# Sleep staging from raw wrist photoplethysmography and accelerometry in children with and without neurodevelopmental conditions

**DOI:** 10.64898/2026.12.09.26370020

**Authors:** Micha Hacohen

## Abstract

Wrist-worn devices can measure sleep across many nights at home, but their accuracy for sleep staging in children with neurodevelopmental conditions is unknown. We trained the same deep network on raw wrist photoplethysmography (PPG) and accelerometer signals together, on PPG alone and on accelerometry alone, against home EEG recorded on 1,977 nights from 185 children aged 10–18 years, 123 with autism and/or ADHD, using cross-validation by family. All three networks separated sleep from wake equally well (kappa 0.85), far better than the manufacturer’s algorithm (0.69). The PPG-only network staged sleep as accurately as PPG and motion together (four-stage kappa 0.71), whereas the motion-only network was less accurate (0.62), particularly for REM sleep. These results held against a consensus of three automatic EEG scorers, and accuracy did not differ between children with and without neurodevelopmental conditions. The PPG signal carries the information needed to stage sleep at the wrist.

## Introduction

Sleep disturbances are among the most common co-occurring conditions in children with neurodevelopmental conditions. A recent meta-analysis of 22 studies estimated that 60% of children and adolescents with autism have a sleep disorder^1^, and a population-based study reported frequent sleep problems in 53% of young autistic children, compared with 32% of typically developing children^2^. Similarly, sleep problems are reported in an estimated 25–50% of individuals with ADHD^3^, and 44.8% of children in one ADHD sample had moderate or severe sleep problems^4^. Note that sleep in children with neurodevelopmental conditions also varies considerably from one night to the next^5,6^. Capturing this variability, therefore, requires recordings across many nights. Indeed, even in healthy adults, a reliable estimate of wake after sleep onset (WASO) required about four nights of home recording^7^.

Polysomnography (PSG), the gold standard for measuring sleep, is difficult to perform across multiple nights, particularly in children with neurodevelopmental conditions. In one study, for example, autistic individuals required an average of 16 days of systematic desensitization to complete ambulatory PSG, compared with about 1 day for typically developing participants^8^. Moreover, parents of children with neurodevelopmental conditions, and particularly of autistic children, often report that sleep during in-laboratory PSG does not represent their child’s typical sleep at home^9^. Wearable EEG headbands offer an alternative that can be used at home across multiple nights. The automatic sleep staging algorithm of the Dreem headband, for example, agreed with consensus scoring on 83.5% of epochs in adults, close to the 86.4% agreement among expert scorers^10^, and performed moderately well in older adults^11^.

However, headbands still require children to sleep with sensors on their head. Wrist-worn devices are easier to wear for long periods: 84% of young autistic children completed actigraphy monitoring in one feasibility study^12^, although some children with neurodevelopmental conditions cannot tolerate wrist devices either^13^. The main limitation of wrist-worn devices is their accuracy. Consumer sleep trackers detect sleep well but wake poorly, with epoch-by-epoch specificity of 0.18–0.54 relative to PSG^14^, and their agreement on sleep stages is low (Cohen’s kappa of 0.20–0.52 for multi-stage classification in healthy adults;^15^.

Wristband Fitbit models, for example, tend to overestimate total sleep time and underestimate WASO^16^, and actigraphy in autistic children showed high sensitivity (0.94) but moderate specificity (0.5) for sleep relative to PSG^17^. In our previous work with the Empatica EmbracePlus wristband in the Simons Sleep Project (SSP), the manufacturer’s sleep algorithm was oversensitive to awakenings and yielded WASO estimates that were twice as high as those of the other devices^18^. Additionally, manufacturer algorithms are typically proprietary and closed-source and can change without notice, which limits the transparency and reproducibility of research that relies on them.

Several studies have combined wrist PPG, or the heart rate derived from it, with accelerometry to classify sleep stages. In healthy adults, models built on hand-crafted features reached four-class (wake, light, deep and REM sleep) kappas of 0.42 with PPG-derived heart rate variability and accelerometry^19^ and 0.52 with PPG and accelerometry from a consumer wristband^20^, and a model that used raw acceleration and PPG heart rate from a consumer smartwatch separated sleep from wake with 90% accuracy^21^. Adding cardiac signals to movement improves accuracy: a wristband that combines PPG with accelerometry detected wake with more than twice the specificity of research-grade actigraphy (0.69 vs. 0.29–0.33) while detecting sleep equally well^22^, and the four-class accuracy of a ring device rose from 57% with accelerometry alone to 79% when PPG-derived heart rate variability, temperature and circadian features were added^23^. More recent deep networks that read wrist PPG, with or without accelerometry, reached four-class kappas of 0.58–0.65^24–26^, and a network that read the raw PPG waveform of clinical recordings reached 0.75^27^. In contrast, commercial wrist devices with proprietary algorithms reached kappas of only 0.21–0.53 against PSG^28^.

However, most of these models were developed in adults or in patients referred to sleep clinics, often with clinical-grade sensors^26,27,29,30^, and models trained on clinical recordings lose accuracy when they are applied to consumer wristbands. For example, a model trained on electrocardiogram features from more than 5,000 clinical recordings reached a four-class kappa of 0.33 when applied to PPG from the Empatica E4 wristband, and 0.44 after it was retrained with the wristband’s PPG and accelerometry^31^. Similarly, in SSP data, a publicly available PPG foundation model reached a macro F1 of 0.38 without retraining, compared with 0.71 for models trained on features of the wristband’s own PPG^32^.

Wrist devices typically record acceleration and PPG, from which both movement and the pulse waveform, including heart rate and its variability, can be estimated. Movement mainly separates wake from sleep, whereas heart rate and its variability change across sleep stages with autonomic activity, particularly between REM and NREM sleep. Autonomic changes alone, however, do not separate all sleep stages accurately: a network that classified sleep stages from heart rate variability of the electrocardiogram reached a four-class kappa of about 0.6^29^. Nevertheless, PPG was the only wrist modality that detected REM sleep well in one study^24^, PPG was the most informative single wrist signal for sleep staging in adults recorded with the Empatica E4^33^ and in SSP data^32^, and sleep staging from movement alone was considerably less accurate than staging that also used autonomic and circadian features^23^. However, these comparisons used hand-crafted features or short windows, mostly in adults recorded in sleep laboratories or clinics. It therefore remains unclear whether the accelerometer adds information once a model reads the raw PPG signal across the whole night, and how well each sensor alone stages sleep in children at home.

Existing wrist-based models have further limitations. First, few studies have validated wrist-based sleep staging in children^26,30^, and, to our knowledge, none in children with autism or ADHD. It is therefore unclear whether accuracy differs between children with and without neurodevelopmental conditions, which would bias comparisons of sleep across these groups. Second, a staging algorithm is useful only if it generalizes to new individuals. Accuracy is usually reported over all epochs pooled across participants, which does not show whether a model is accurate in most individuals or only on average. Third, high-quality reference labels come mostly from PSG recorded in sleep laboratories, which is difficult to obtain for large numbers of children and nights. Training on home recordings instead requires automatically scored home EEG, whose quality declines across the night^32^. Since expert scorers themselves agree poorly on some stages, with a kappa of only 0.24 for N1^34^, the selection of reliable reference labels from home EEG is critical.

Here, we used data from the SSP^18^, which contains synchronized home recordings from an EmbracePlus wristband and a Dreem EEG headband, to examine 1,977 nights from 185 children, 10–18 years old, who were typically developing or had autism, ADHD, or both. We selected reliable stretches of the automatically scored EEG across the whole night and used them to train the same deep network on three combinations of the wristband’s raw signals: PPG and accelerometry together, PPG alone, and accelerometry alone. We compared the three networks with the EEG on 30-s epochs and on nightly sleep measures, and with the wristband’s own sleep algorithm and a published approach that combines PPG heart rate and accelerometry^21^, retrained on the same data. Using cross-validation by family, every child was scored by a network that had not seen that child or their siblings. This allowed us to assess accuracy in each child separately and to test whether accuracy differed between children with and without neurodevelopmental conditions, or with age.

## Results

### Example nights

Figure 1 shows the hypnograms of three nights at the 10th, 50th and 90th percentile of the pulse + motion network’s per-night four-stage kappa on reliable-stretch epochs (0.50, 0.71 and 0.84), together with Dreem and the wristband’s own sleep detection. In the 50th- and 90th-percentile nights, the networks identified sleep onset and the main periods of N3 and REM sleep scored by Dreem, but missed some of the brief awakenings. In the 10th-percentile night, all networks scored more REM sleep than Dreem, the motion-only network most of all, and the motion-only network scored REM sleep in more fragmented periods than the pulse-based networks.

**Figure 1.**
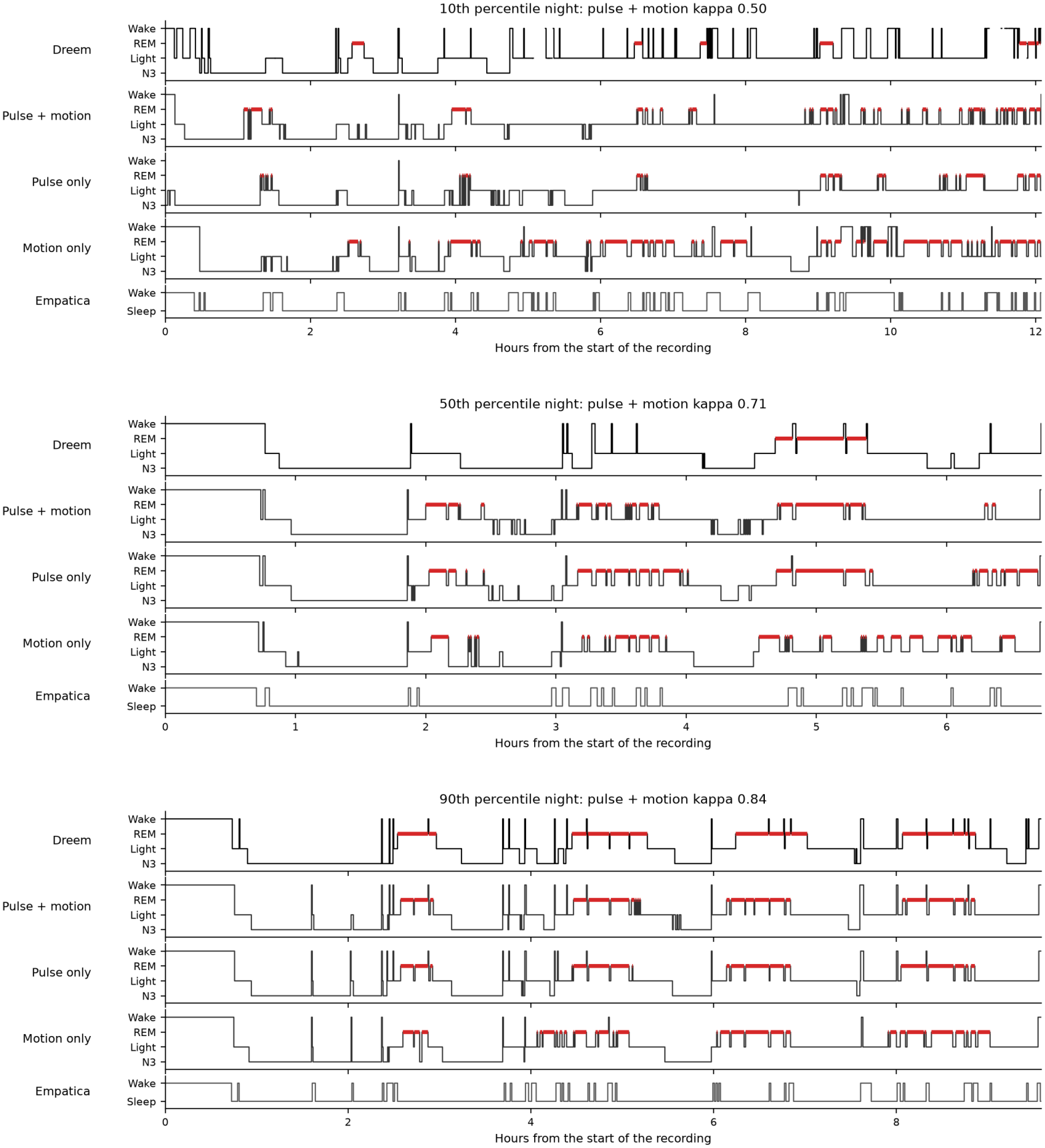
Hypnograms of three nights at the 10th, 50th and 90th percentile of the pulse + motion network’s per-night four-stage kappa (reliable-stretch epochs). From top to bottom: Dreem (reference; gaps are unscored epochs), the three networks and Empatica’s own sleep detection (wake and sleep only). REM is drawn in red.

### Sleep/wake and four-stage agreement

Classification of sleep/wake epochs was highly accurate when using motion data (kappa = 0.85), PPG data (0.85), or both (0.85). All three networks had high F1 for sleep (0.98) and wake (0.87–0.88; Table 1) and separated sleep from wake considerably better than the wristband’s own sleep algorithm (kappa 0.69; F1 0.94 and 0.75). Wake recall was similar for the three networks (82%). The published approach that combines activity counts, heart rate variability and time of night^21^, retrained on the same data, reached a wake/sleep kappa of 0.72–0.78 with its four classifiers and a kappa of 0.43–0.50 for wake, NREM and REM sleep (REM F1 0.00–0.40), against 0.65–0.77 for the three networks (REM F1 0.56–0.75; Supplementary Table S2).

**Table 1.**
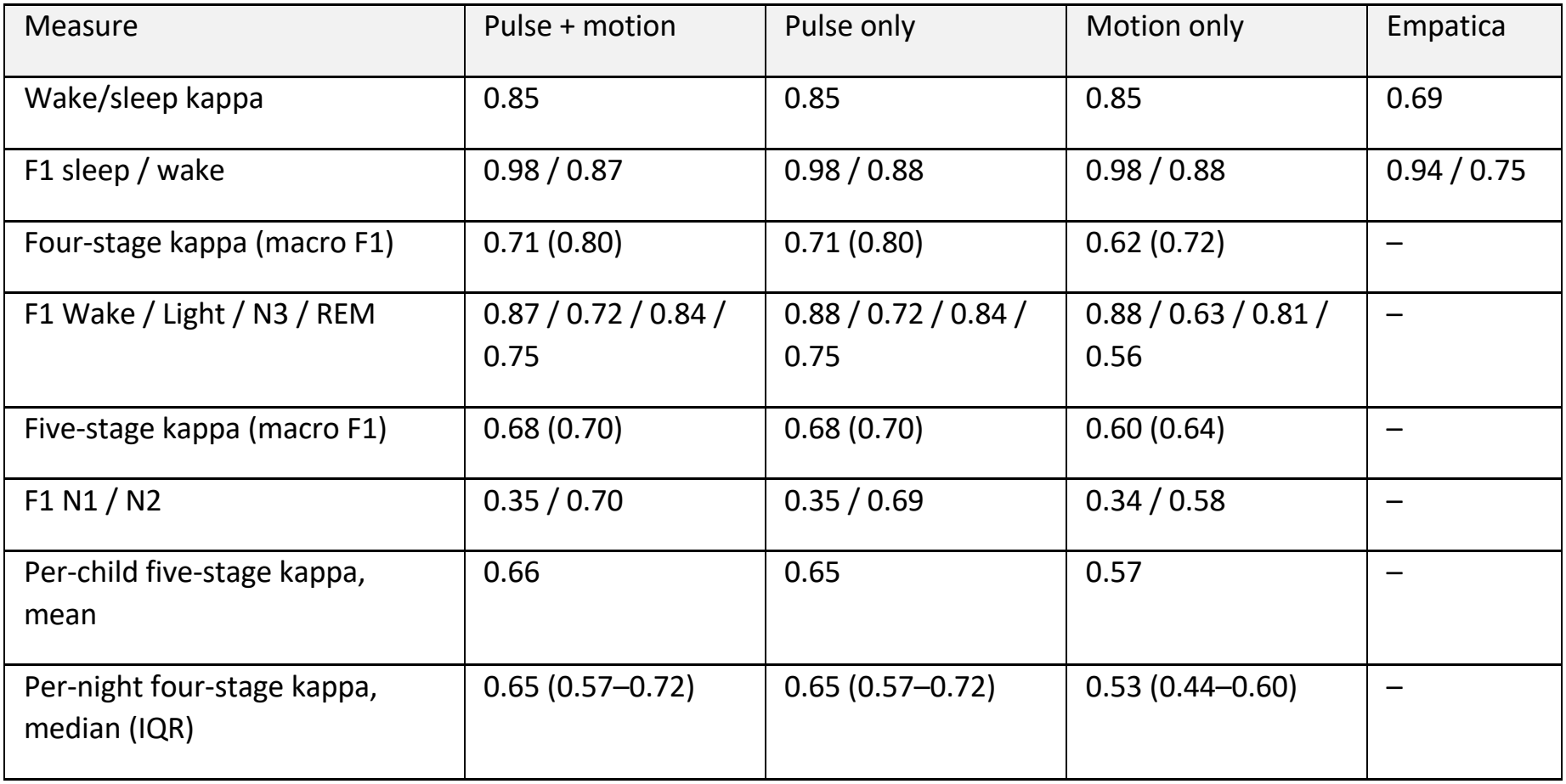
Epoch-level agreement with Dreem on reliable-stretch epochs (936,739 epochs; Empatica: 930,772 epochs with a sleep code and ≥ 50% wear). Empatica’s algorithm scores only wake and sleep. Per-child kappa: 176 children with ≥ 200 reliable epochs; per-night kappa: all epochs scored by Dreem in each of 1,181–1,182 nights.

| Measure | Pulse + motion | Pulse only | Motion only | Empatica |
|---|---|---|---|---|
| Wake/sleep kappa | 0.85 | 0.85 | 0.85 | 0.69 |
| F1 sleep / wake | 0.98 / 0.87 | 0.98 / 0.88 | 0.98 / 0.88 | 0.94 / 0.75 |
| Four-stage kappa (macro F1) | 0.71 (0.80) | 0.71 (0.80) | 0.62 (0.72) | – |
| F1 Wake / Light / N3 / REM | 0.87 / 0.72 / 0.84 / 0.75 | 0.88 / 0.72 / 0.84 / 0.75 | 0.88 / 0.63 / 0.81 / 0.56 | – |
| Five-stage kappa (macro F1) | 0.68 (0.70) | 0.68 (0.70) | 0.60 (0.64) | – |
| F1 N1 / N2 | 0.35 / 0.70 | 0.35 / 0.69 | 0.34 / 0.58 | – |
| Per-child five-stage kappa, mean | 0.66 | 0.65 | 0.57 | – |
| Per-night four-stage kappa, median (IQR) | 0.65 (0.57–0.72) | 0.65 (0.57–0.72) | 0.53 (0.44–0.60) | – |

The pulse-only network staged sleep as accurately as the pulse + motion network, whereas the motion-only network was considerably less accurate (Table 1). Four-stage kappa was 0.71 for both pulse-based networks and 0.62 for the motion-only network, and macro F1 was 0.80 and 0.72, respectively. The three networks performed similarly for Wake (F1 0.87–0.88) and N3 (0.81–0.84). The differences were in REM and light sleep: REM F1 was 0.75 for both pulse-based networks and 0.56 for the motion-only network, and Light F1 was 0.72 and 0.63. In the confusion matrices (Supplementary Figure S1), the pulse-based networks recognised 76–77% of Dreem REM epochs and 75–76% of Light epochs, whereas the motion-only network recognised 62% of each; it read 21% of Light epochs as REM and 28% of REM epochs as Light. All three networks read 12–13% of Dreem Wake epochs as Light. Computed separately for each child, F1 showed the same pattern (Figure 2A): the motion-only network had lower Light, N3 and REM F1 than both pulse-based networks (Holm-corrected p < 0.001; per-child REM F1 0.50 vs 0.67– 0.68), whereas the two pulse-based networks differed only slightly in Light F1 (0.69 vs 0.70 for pulse only and pulse + motion, Holm-corrected p = 0.04) and did not differ for any other stage (p ≥ 0.48).

**Figure 2.**
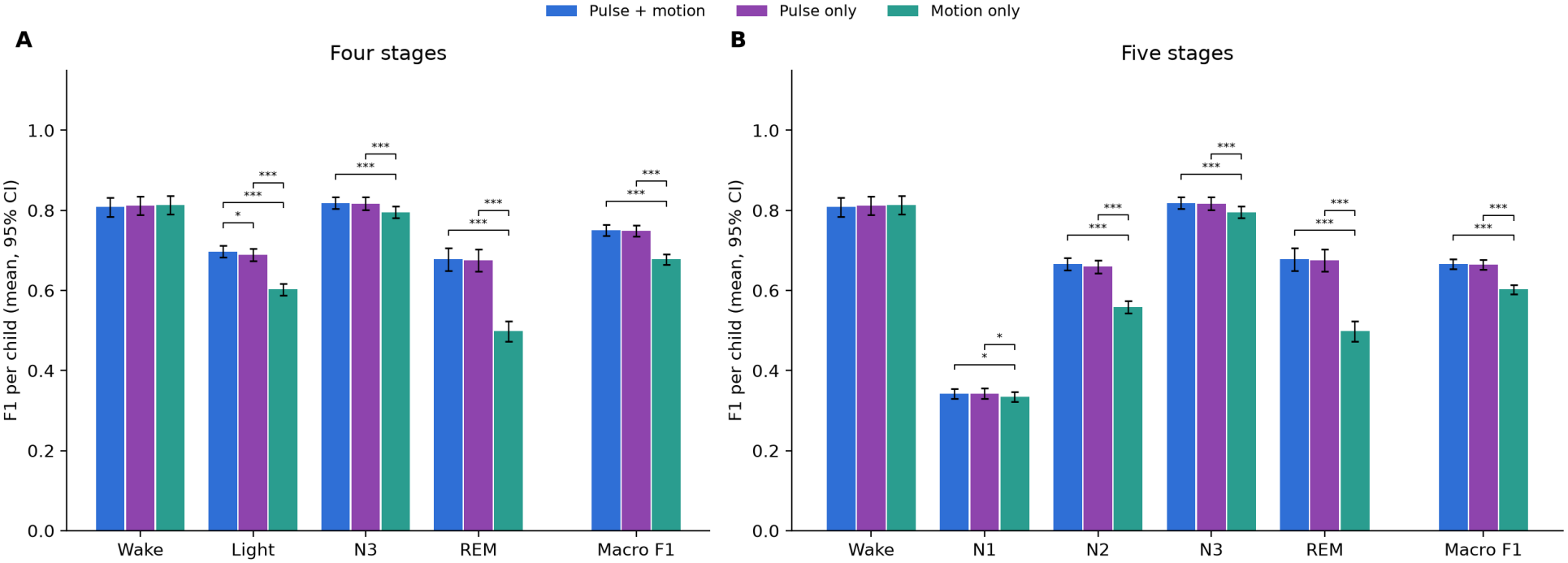
F1 per stage computed separately for each child, for the three networks (mean and 95% confidence interval across children; 176 children with ≥ 200 reliable-stretch epochs, each stage in the children with ≥ 10 Dreem epochs of that stage). (A) Four stages (N1 and N2 merged into Light) and macro F1. (B) Five stages. Brackets mark pairwise differences (Wilcoxon signed-rank tests, Holm-corrected within each stage): * p < 0.05, ** p < 0.01, *** p < 0.001.

### Validation against a consensus of three automatic scorers

To test whether the accuracy of the networks depended on errors of the Dreem algorithm, we scored them against the epochs on which Dreem, YASA and POPS agreed. Of the 935,069 reliable-stretch epochs scored by all three, YASA agreed with Dreem with a five-stage kappa of 0.60 and POPS with a kappa of 0.50, and all three agreed on 491,837 epochs (53%). The consensus retained 70% of N3, 55% of N2, 35% of wake and 33% of REM epochs, but fewer than 1% of N1 epochs. Against this consensus, both pulse-based networks reached a four-stage kappa of 0.78 (macro F1 0.84), compared with 0.71 against Dreem on the same epochs, whereas the motion-only network reached 0.67 (Supplementary Table S6). The difference between the sensors was largest in REM sleep (F1 0.78 for the pulse-based networks and 0.52 for the motion-only network), and the pulse-only network had a higher four-stage kappa than the motion-only network in 89% of children (169 children with ≥ 200 consensus epochs; Wilcoxon p < 10⁻²²). Wake/sleep kappa against the consensus was 0.88 for the three networks and 0.71 for the wristband’s own algorithm.

### Five stages: N1 and N2

With N1 and N2 separated, five-stage kappa was 0.68 for both pulse-based networks and 0.60 for the motion-only network (Table 1). N1 was the weakest stage for all three networks (F1 0.34–0.35): the networks found 78% of Dreem N1 epochs, but only 22–23% of the epochs they called N1 were N1. Per child, N1 F1 was slightly lower for the motion-only network than for the pulse-based networks (0.33 vs 0.34, Holm-corrected p = 0.03 and 0.04; Figure 2B). Per night, the networks over-counted N1 (65, 64 and 66 min for pulse + motion, pulse only and motion only, against 24 min for Dreem) and under-counted N2 (159, 157 and 130 min, against 191 min). Their N1 minutes tracked Dreem’s moderately (r = 0.66, 0.67 and 0.69; within-child r = 0.55, 0.57 and 0.64).

### Accuracy per child

The same pattern was evident when accuracy was computed separately for each child, from the predictions made when the child’s family was in the test fold (Figure 3). The pulse-only network had a higher five-stage kappa than the motion-only network in 89% of children (mean 0.65 vs 0.57, Wilcoxon p < 10⁻²²) and a higher REM F1 in 91% (0.67 vs 0.50, p < 10⁻²⁵), and the pulse + motion network was higher than the motion-only network in 86% of children (p < 10⁻²²). The pulse-only and pulse + motion networks did not differ (five-stage kappa 0.653 vs 0.657, p = 0.98; four-stage kappa p = 0.54; macro F1 p = 0.45; REM F1 p = 0.52). Wake F1 did not differ between the three networks (0.80–0.81, p ≥ 0.43). Per night, computed on all epochs scored by Dreem rather than on reliable stretches, the median four-stage kappa was 0.65 for both pulse-based networks (interquartile ranges 0.57–0.72 and 0.57–0.72) and 0.53 (0.44–0.60) for the motion-only network; the median wake/sleep kappa was 0.69–0.70, against 0.43 for the wristband’s own algorithm. These values are lower than the epoch-level kappa on reliable stretches, partly because they include epochs that Dreem scored late at night despite heavy EEG noise.

**Figure 3.**
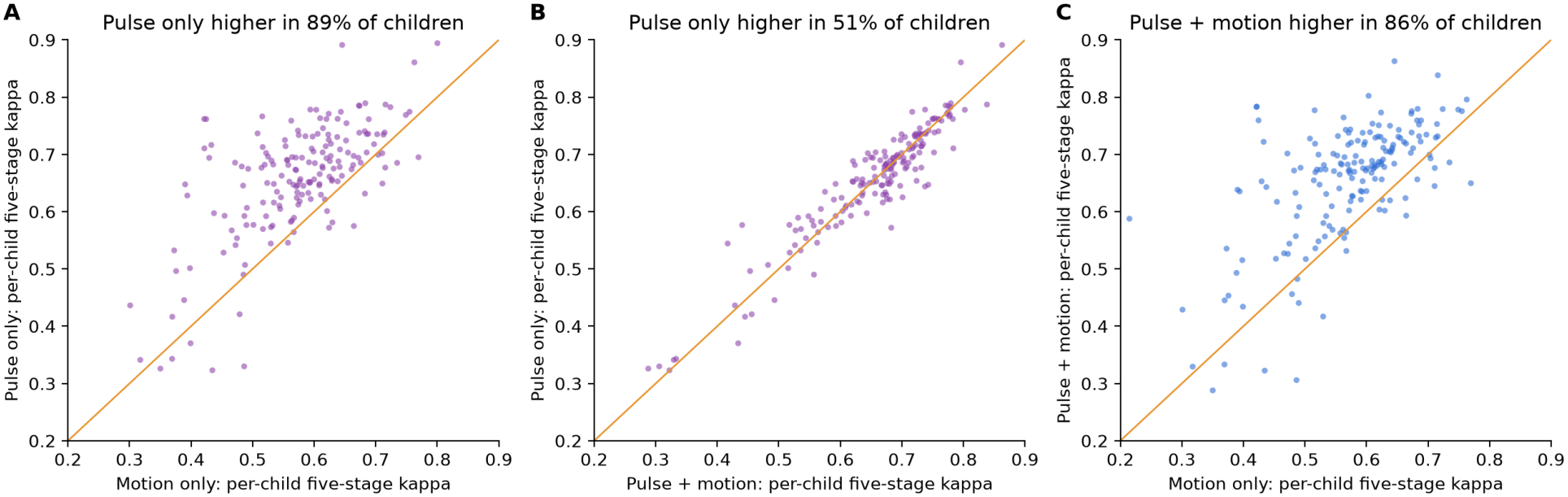
Per-child five-stage kappa (176 children with ≥ 200 reliable epochs): (A) pulse only against motion only, (B) pulse only against pulse + motion, (C) pulse + motion against motion only. The line is identity.

### Night-level sleep measures

The three networks measured sleep onset latency closely (bias −1.1 to −1.4 min, r = 0.87–0.90, within-child r = 0.82–0.88) and total sleep time with high correlation (r = 0.91–0.92, within-child r = 0.89), but over-estimated total sleep time by 28–29 min per night (Table 2, Supplementary Figures S2 and S3).

**Table 2.** Night-level agreement with Dreem (1,182 nights, 163 children; Empatica: measures that do not need stages). Bias and 95% limits of agreement (LoA) are model − Dreem; MAE, mean absolute error; ICC, ICC(A,1); child-mean r in the 129 children with ≥ 3 nights.

| Measure | Dreem mean (SD) | Model | Bias (95% LoA) | MAE | r | ICC | Within-child r | Child-mean r |
|---|---|---|---|---|---|---|---|---|
| Total sleep time (min) | 451.7 (107.0) | Pulse + motion | +28.1 (-63.0 to 119.2) | 36.0 | 0.91 | 0.88 | 0.89 | 0.91 |
|  |  | Pulse only | +28.3 (-61.3 to 117.8) | 35.4 | 0.91 | 0.88 | 0.89 | 0.91 |
|  |  | Motion only | +29.4 (-58.5 to 117.3) | 36.4 | 0.92 | 0.88 | 0.89 | 0.91 |
|  |  | Empatica | -36.4 (-154.9 to 82.1) | 48.3 | 0.83 | 0.78 | 0.85 | 0.74 |
| Sleep onset latency (min) | 35.6 (41.3) | Pulse + motion | -1.4 (-41.9 to 39.1) | 7.4 | 0.89 | 0.89 | 0.87 | 0.96 |
|  |  | Pulse only | -1.4 (-40.0 to 37.2) | 7.2 | 0.90 | 0.90 | 0.88 | 0.97 |
|  |  | Motion only | -1.1 (-45.8 to 43.5) | 8.3 | 0.87 | 0.86 | 0.82 | 0.95 |
|  |  | Empatica | -2.2 (-41.8 to 37.4) | 7.8 | 0.90 | 0.89 | 0.88 | 0.96 |
| WASO (min) | 26.1 (33.6) | Pulse + motion | -9.5 (-69.7 to 50.6) | 16.6 | 0.57 | 0.55 | 0.49 | 0.83 |
|  |  | Pulse only | -9.4 (-68.3 to 49.4) | 16.1 | 0.56 | 0.53 | 0.47 | 0.84 |
|  |  | Motion only | -11.0 (-70.1 to 48.0) | 16.8 | 0.56 | 0.53 | 0.54 | 0.68 |
|  |  | Empatica | +51.4 (-32.1 to 134.9) | 55.6 | 0.42 | 0.22 | 0.34 | 0.48 |
| Light sleep (% of sleep) | 47.4 (10.5) | Pulse + motion | +0.7 (-20.7 to 22.0) | 8.3 | 0.32 | 0.30 | 0.41 | 0.18 |
|  |  | Pulse only | -0.1 (-21.5 to 21.2) | 8.3 | 0.31 | 0.30 | 0.40 | 0.19 |
|  |  | Motion only | -5.3 (-28.5 to 18.0) | 10.1 | 0.15 | 0.12 | 0.21 | 0.07 |
| N3 (% of sleep) | 32.0 (10.9) | Pulse + motion | -2.0 (-22.7 to 18.7) | 8.2 | 0.43 | 0.41 | 0.53 | 0.35 |
|  |  | Pulse only | -1.0 (-21.7 to 19.7) | 8.2 | 0.42 | 0.40 | 0.56 | 0.32 |
|  |  | Motion only | +0.1 (-19.8 to 20.0) | 7.7 | 0.44 | 0.42 | 0.48 | 0.41 |
| REM (% of sleep) | 20.6 (8.2) | Pulse + motion | +1.3 (-13.7 to 16.3) | 5.7 | 0.45 | 0.42 | 0.49 | 0.36 |
|  |  | Pulse only | +1.2 (-14.1 to 16.4) | 5.8 | 0.41 | 0.38 | 0.52 | 0.25 |
|  |  | Motion only | +5.2 (-12.9 to 23.3) | 8.2 | 0.26 | 0.20 | 0.27 | 0.31 |

Child means agreed as well or better (r = 0.91–0.97; Figure 4). WASO was tracked moderately (r = 0.56– 0.57; within-child r = 0.47–0.54; child-mean r = 0.68–0.84) and under-estimated by 9.4–11.0 min. The wristband’s own algorithm measured sleep onset latency as closely (r = 0.90) but erred in the opposite direction: it under-estimated total sleep time by 36 min and over-estimated WASO by 51 min (r = 0.42). Per-night stage proportions agreed less well (r = 0.15–0.45; Table 2, Supplementary Figure S4); the motion-only network over-estimated REM by 5.2 and under-estimated Light sleep by 5.3 percentage points of sleep.

**Figure 4.**
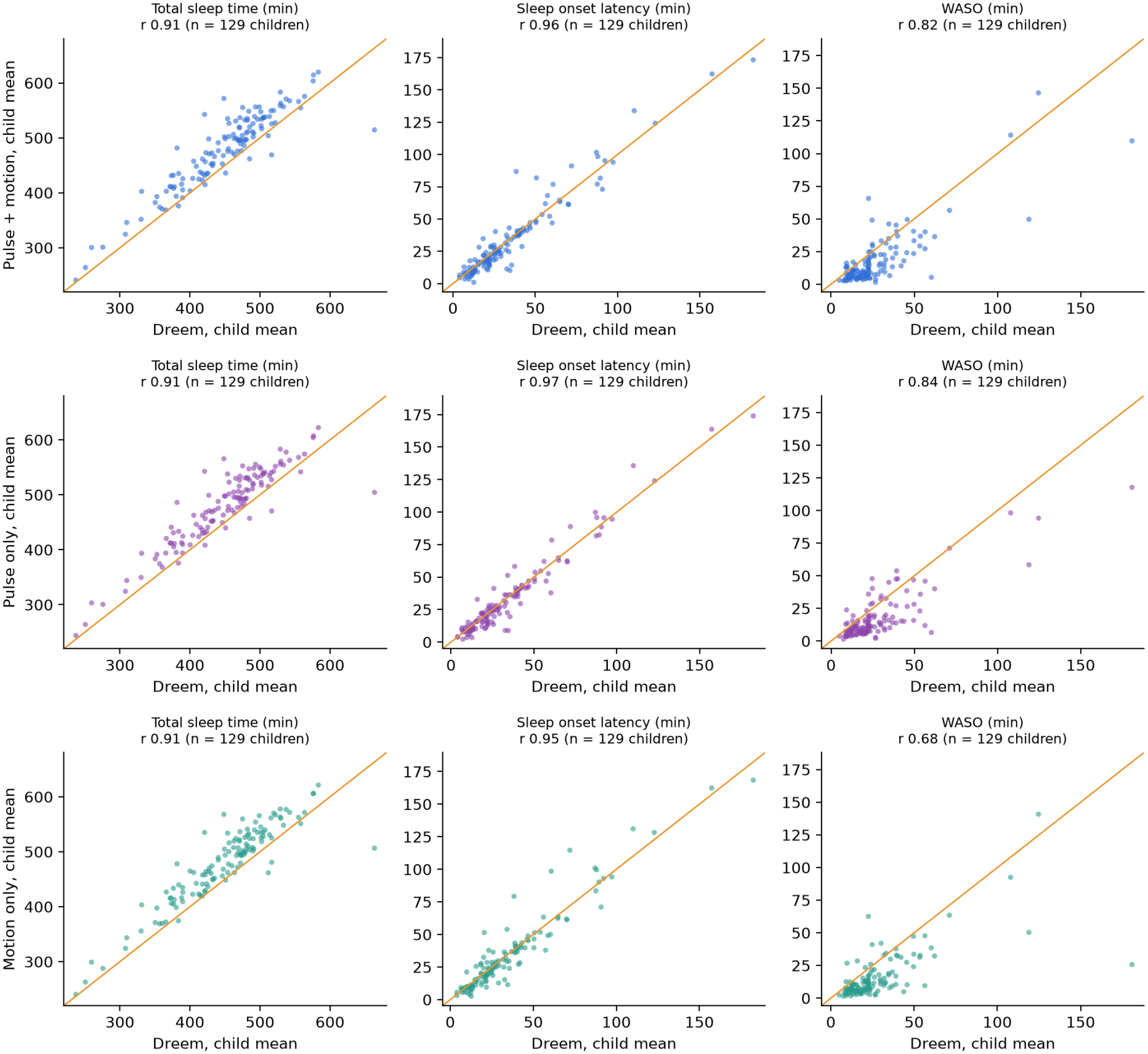
Night-level measures averaged per child for the three networks against Dreem (129 children with ≥ 3 nights in the night-level set; each point is a child). The line is identity; panel titles give Pearson’s r. Per-night scatter plots and Bland–Altman plots are shown in Supplementary Figures S2 and S3.

### Neurodevelopmental conditions and age

Staging accuracy did not differ between children with and without neurodevelopmental conditions, and did not depend on age (Table 3, Figure 5). In mixed models with a random intercept for family, NDD did not change five-stage kappa for any of the networks (b = +0.011, +0.008 and +0.018, p = 0.55, 0.65 and 0.29). Age had no effect on kappa (p ≥ 0.08), and REM F1 increased slightly with age for both pulse-based networks (+0.013 per year for both, p = 0.042 and 0.040). Children with NDD had higher wake F1 with all three networks (+0.06, p = 0.015–0.040); they also had more wake to detect. At night level, absolute WASO errors tended to be larger in children with NDD (+3.5 to +5.9 min), in line with their higher WASO, but not significantly (p = 0.10–0.41). Absolute TST errors did not differ between groups (p ≥ 0.49) and decreased slightly with age for the pulse + motion and motion-only networks (−2.3 and −2.7 min per year, p = 0.036 and 0.008; pulse only −2.0 min, p = 0.075). None of these p-values is corrected for multiple comparisons.

**Figure 5.**
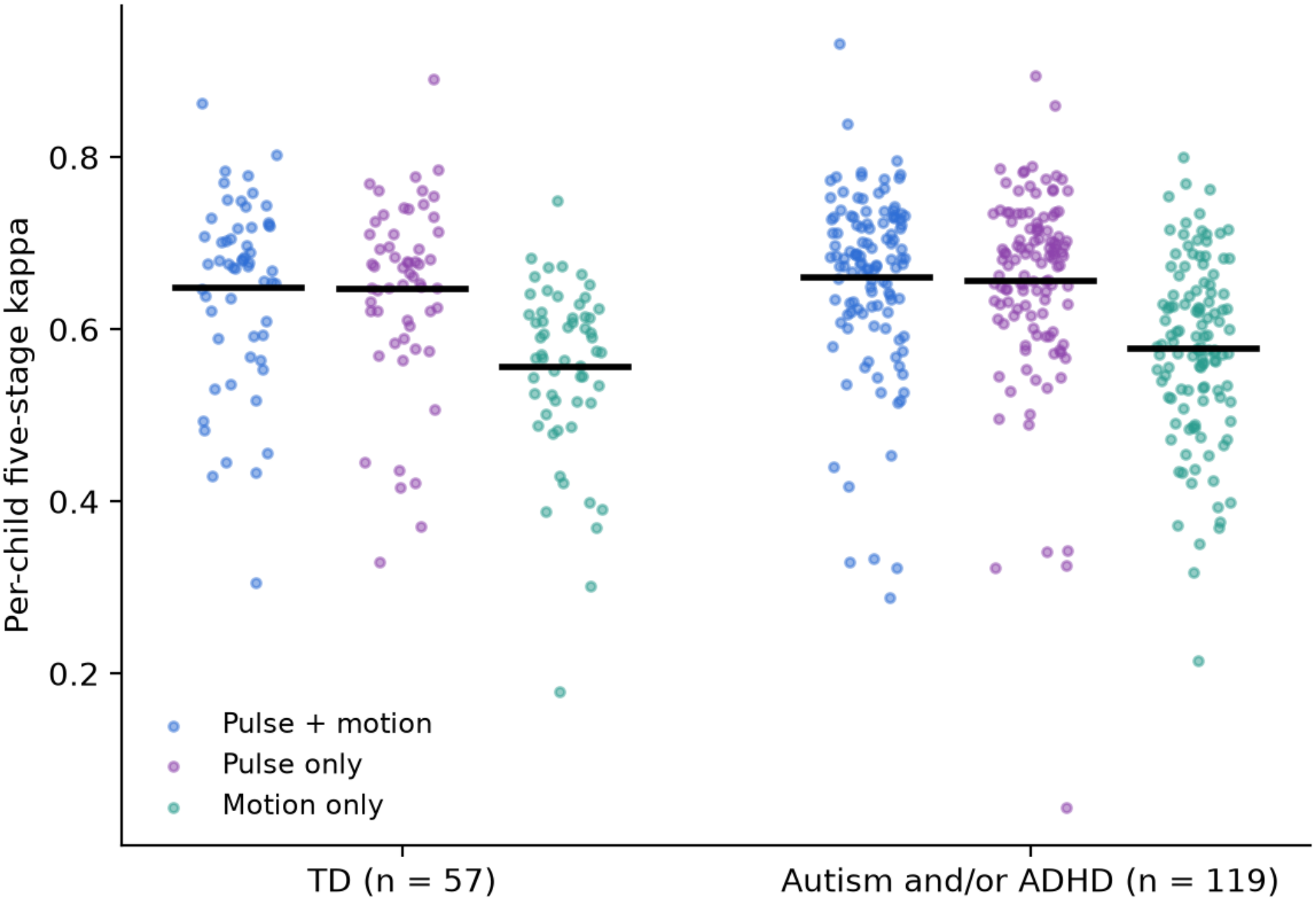
Per-child five-stage kappa (176 children) in typically developing children and children with autism and/or ADHD, for the three networks. Bars are group means.

**Table 3.** Per-child accuracy by group (means; TD, typically developing; NDD, autism and/or ADHD) and mixed-model effects of NDD and age (random intercept for family; adjusted for sex). Five-stage kappa and wake F1: 176 children (57 TD, 119 NDD); REM F1: 174; absolute WASO error: 163.

| Network | Measure | TD | NDD | NDD effect b (p) | Age effect b/year (p) |
|---|---|---|---|---|---|
| Pulse + motion | Five-stage kappa | 0.65 | 0.66 | +0.011 (0.55) | +0.000 (0.95) |
|  | Wake F1 | 0.76 | 0.83 | +0.056 (0.04) | +0.004 (0.55) |
|  | REM F1 | 0.69 | 0.67 | -0.036 (0.22) | +0.013 (0.04) |
|  | \|WASO error\| (min) | 15.7 | 22.5 | +5.9 (0.10) | -0.2 (0.82) |
| Pulse only | Five-stage kappa | 0.65 | 0.66 | +0.008 (0.65) | -0.000 (0.91) |
|  | Wake F1 | 0.76 | 0.83 | +0.062 (0.02) | +0.005 (0.35) |
|  | REM F1 | 0.69 | 0.67 | -0.040 (0.15) | +0.013 (0.04) |
|  | \|WASO error\| (min) | 16.5 | 20.6 | +5.1 (0.11) | -0.1 (0.90) |
| Motion only | Five-stage kappa | 0.56 | 0.58 | +0.018 (0.29) | -0.006 (0.08) |
|  | Wake F1 | 0.76 | 0.83 | +0.056 (0.03) | +0.008 (0.17) |
|  | REM F1 | 0.51 | 0.49 | -0.017 (0.51) | +0.000 (0.95) |
|  | \|WASO error\| (min) | 17.9 | 21.2 | +3.5 (0.41) | -0.7 (0.46) |

## Discussion

Wrist-worn devices can measure sleep across many nights at home, which is particularly valuable for children who cannot tolerate EEG recordings. Our results reveal that the information needed to stage sleep at the wrist is carried by the PPG signal. A deep network that read only the raw PPG signal staged sleep as accurately as the same network reading pulse and motion together, reaching a four-stage kappa of 0.71, whereas a network that read only motion separated sleep from wake equally well but staged sleep considerably less accurately, particularly REM and light sleep (Table 1, Figure 2, Supplementary Figure S1). This difference was evident in the large majority of individual children (Figure 3). All three networks separated sleep from wake far better than the wristband’s own algorithm and measured sleep onset latency and total sleep time with high correlation, both from night to night and across children (Table 2, Figure 4). Most importantly, staging accuracy did not differ between children with and without neurodevelopmental conditions or across ages 10–18 (Table 3).

Remarkably, removing the accelerometer did not reduce staging accuracy at all, whereas removing the PPG signal reduced it substantially. The losses without the pulse were concentrated in REM and N2 sleep, which the motion-only network confused with each other, while deep sleep and wake were nearly unaffected (Figure 2, Supplementary Figure S1). These results suggest that the accelerometer adds little once the raw PPG signal is available, and that the PPG signal carries most of the information that distinguishes sleep stages at the wrist. This is in line with previous work showing that PPG was the only wrist modality that detected REM sleep well^24^, that PPG was the most informative single wrist signal for staging in adults recorded with the Empatica E4^33^ and in SSP data^32^, and that staging from movement alone was considerably less accurate than staging that also used autonomic features^23^. An important novelty of the current study was the comparison of the sensors with an identical network that read the raw waveforms across the whole night, in children recorded at home across many nights, which shows that these conclusions do not depend on the choice of hand-crafted features.

We believe that the PPG signal reflects the changes in autonomic activity that accompany sleep stages, such as changes in heart rate, its variability and pulse amplitude, which separate REM from NREM sleep when both are periods of stillness. Movement, in contrast, mainly separates wake from sleep. The finding that the pulse-only network also detected wake as well as the full network suggests that movement is also visible in the PPG signal, which is sensitive to motion. Note that these comparisons cannot determine which features of the PPG signal the networks use. Nevertheless, they have practical implications: nights in which the accelerometer is missing, and devices that record a raw PPG waveform, can be staged with the same accuracy, whereas accelerometer-only devices, such as research actigraphs, may be suitable for measuring sleep and wake but not REM sleep.

All three networks read the raw signals and the whole night, rather than hand-crafted features of short windows. We believe that this whole-night context helps to separate REM from light sleep, which are both periods of stillness, by their position within the sleep cycle: REM sleep follows periods of N2 and N3 sleep, recurs across the night and dominates its final hours. This interpretation is in line with previous studies showing that longer input windows improve staging from wrist accelerometry and PPG^24^ and that recurrent networks outperform classifiers without temporal context when staging sleep from heart rate variability^29^. Indeed, a gradient-boosted tree model built on hand-crafted features of the wristband’s minute-level signals staged sleep less accurately than the pulse + motion network (Supplementary Tables S3 and S4, Supplementary Figure S5), and one recent study that used SSP data reported a similar four-class kappa for such a model^32^. Similarly, the networks staged sleep more accurately than a published approach that combines activity counts, heart rate variability and time of night with conventional classifiers^21^, retrained on the same data (Supplementary Table S2). Note that the networks require only the raw signals and a start time and do not depend on the manufacturer’s proprietary processing.

The agreement achieved here is in line with previous models that staged sleep from cardiac and movement signals^26,29,35^, including a model that performed slightly better in children and adolescents than in adults^26^, and is higher than that reported for the Empatica E4^31^ and for consumer devices^15^. Importantly, most previous wrist-based models were developed in adults or in patients referred to sleep clinics, often with clinical-grade sensors^26,29–31^. Models trained on laboratory or clinical-grade signals have shown limited transfer to wearable recordings at home^32^. In contrast, the networks presented here were trained and tested on wristband recordings from a large and diverse sample of children at home (Table 4), and cross-validation by family showed that their accuracy generalized to children whose families they had not seen, in most children rather than only on average (Figures 2 and 3). The networks also tracked differences in sleep across children and between nights of the same child (Table 2, Figure 4). Nevertheless, comparisons with previous studies should be made with caution, because our reference was automatically scored home EEG rather than expert-scored PSG.

**Table 4.** Sample by group: number of children and paired nights, age and percentage of boys. NDD, autism and/or ADHD (42 autistic, 30 with ADHD, 51 with both).

| Group | Children | Nights | Age, mean (SD) | Male |
|---|---|---|---|---|
| TD | 62 | 567 | 13.2 (2.2) | 50% |
| NDD | 123 | 1,410 | 13.5 (2.1) | 80% |

All three networks over-estimated total sleep time by about 30 minutes and under-estimated WASO (Table 2). These errors share a single source: about one in five Dreem wake epochs was labelled as sleep, mostly as N1, the stage that lies at the border between wake and sleep and that is difficult to distinguish from quiet wakefulness at the wrist. The wristband’s own algorithm erred in the opposite direction and over-estimated WASO about three-fold, as reported in our previous work^18^. Poor detection of wake during the sleep period is a well-known limitation of wrist devices^14,16,17,32,36^, and our results show that it persists with whole-night networks and with either sensor. Since these biases were similar across nights and groups, we suggest that wrist-based WASO and total sleep time are best used for comparing nights and children rather than as absolute durations. Per-night stage proportions agreed less well than epoch-level stages, because differences between nights are small; part of this disagreement may originate from the reference itself, because automatic scoring of home EEG is noisier late in the night.

Separating N1 from N2 reduced overall agreement only slightly, but N1 itself was poorly identified by all three networks (Table 1). The networks over-counted N1 and tracked only moderately which nights contained more of it. This is not surprising, given that N1 is a brief, transitional stage on which expert scorers^34^ and the Dreem algorithm^10^ agree least. We, therefore, interpret the networks’ N1 as a marker of transitions between wake and sleep that may serve as a rough relative index of sleep fragmentation, but not as an estimate of N1 duration.

Training wrist models on large numbers of nights requires automatically scored references, because manual scoring of thousands of nights is impractical. Automatic scoring has been shown to agree with consensus expert scoring better than individual experts do^37^, and the Dreem algorithm performed close to expert scorers in adults^10^. However, headband signal quality declines across the night as electrodes lose contact, and this loss of data has been associated with the children’s behavioural characteristics^32^. By training and testing the networks on reliable stretches across the whole night, defined with the same noise filter used in the SSP Dreem processing pipeline, we obtained labels for late-night REM sleep without teaching the networks the errors of the headband. Importantly, the results did not depend on the errors of the Dreem algorithm: on the epochs on which Dreem agreed with two independent open-source scorers, all networks agreed more closely with the reference, and the advantage of the pulse-based networks over the motion-only network was larger, particularly in REM sleep (Supplementary Table S6). Note that the stages on which scorers agree are also the easier ones, so this comparison supports the ranking of the sensors rather than providing an unbiased estimate of accuracy.

Wearable measures are useful for comparing groups only if their errors do not differ across groups. We did not detect differences in staging accuracy between children with and without autism and/or ADHD, nor an effect of age on staging accuracy, after accounting for siblings (Table 3). This is important, because the validity of actigraphy in children with ADHD has been reported to depend on medication status^38^. Children with autism and/or ADHD in our sample exhibited higher wake detection with all three networks and, although not significantly, larger WASO errors in minutes. We believe that these differences reflect the larger amount of wake in these children rather than a group-specific measurement error. Taken together, these results suggest that wrist-based total sleep time and sleep onset latency can be compared across children with and without autism and/or ADHD, aged 10–18, in the home environment. This is particularly relevant given that sleep onset latency was the only objective sleep measure that differed significantly between autistic children and their siblings in the SSP^18^.

Several limitations should also be considered. First, the reference was automatically scored home EEG rather than expert-scored PSG, and the Dreem algorithm has been validated only in adults^10,11^. A consensus of three automatic scorers supported the main results, but all three scored the same headband signal. Future studies could, therefore, validate the wrist networks against PSG in a subset of children. Second, reliable stretches covered a minority of the night after the first 3 h, so night-level measures still depended on a reference of lower quality late at night, although epoch-level results changed little with stricter or looser rules for selecting reliable stretches (Supplementary Table S1).

Third, all children were 10–18 years old and were recorded with a single wristband model in one study. External validation in younger children, in children with intellectual disability, and with other devices, including accelerometer-only devices, is therefore needed. Fourth, nights in which the wristband was removed were excluded, so performance on partially worn nights is unknown. Fifth, each network was trained once, so the comparison between networks does not include variability across training runs.

Finally, all networks over-estimated total sleep time and under-estimated WASO, so absolute durations should be interpreted with this bias in mind, and the group and age analyses were not corrected for multiple comparisons.

At the wrist, the PPG signal carries the information needed to stage sleep: a deep network that reads only the raw PPG signal and the time of night stages sleep as accurately as one that also reads motion, whereas motion alone suffices for sleep/wake detection but not for staging. These networks stage sleep in children with substantial agreement and with similar accuracy in children with and without neurodevelopmental conditions. Wrist-based sleep/wake detection and sleep onset latency can be used with confidence, total sleep time with a known over-estimate, and WASO with moderate confidence.

We make the trained networks and code openly available as PPGStage (https://github.com/Micha098/PPGStage), enabling sleep to be measured across many nights in children who cannot tolerate EEG recordings. We believe that these tools will be valuable for longitudinal monitoring of sleep in children with neurodevelopmental conditions and for assessing the effects of interventions that target their sleep.

## Methods

We trained the same deep network on three combinations of the wristband’s raw signals, pulse and motion together, pulse only and motion only, and compared each with the automatic sleep staging of a home EEG headband recorded on the same nights. All three networks used the same reference labels, the same architecture and training settings, and the same family-wise cross-validation (Figure 6).

**Figure 6.**
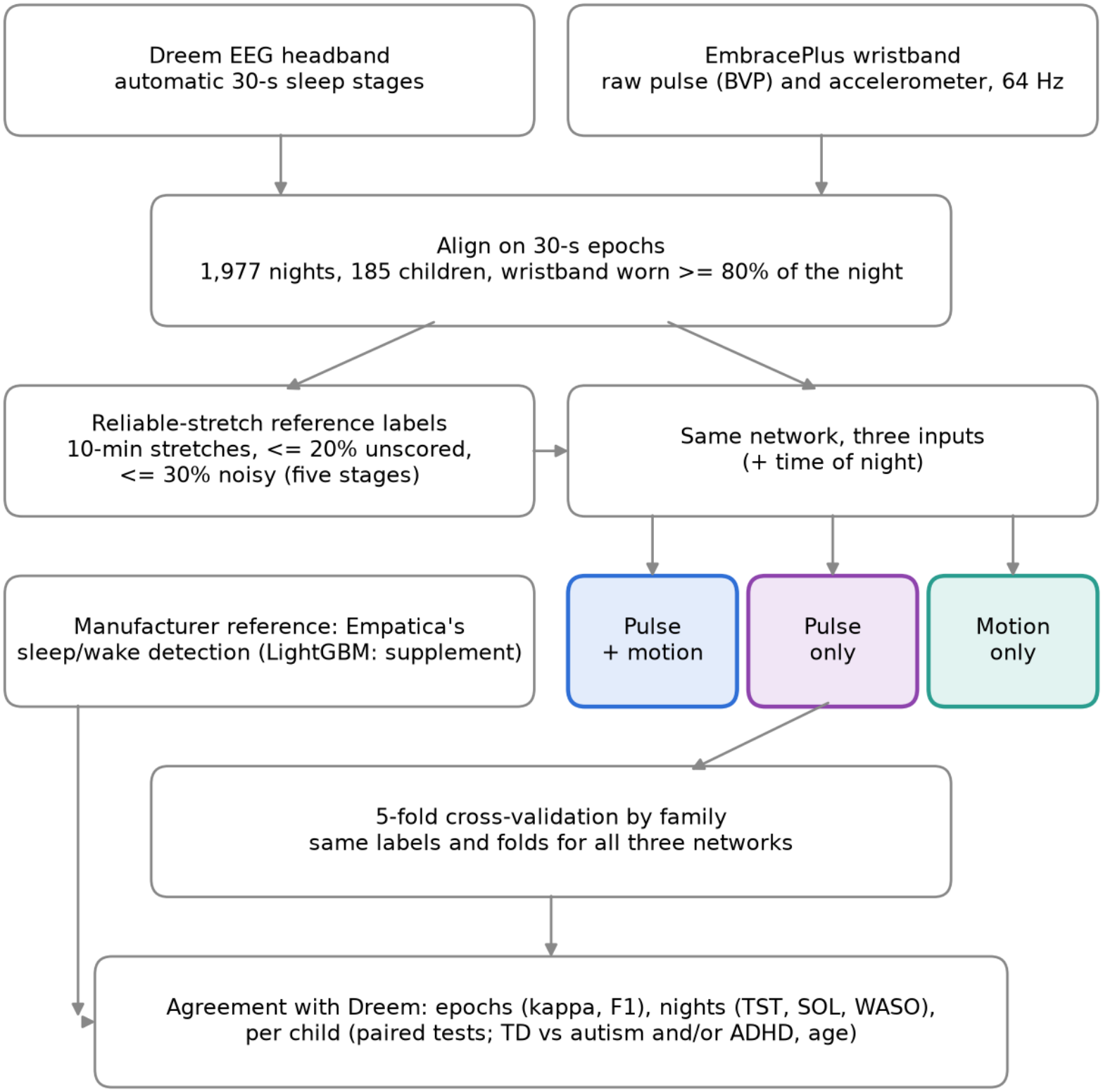
Analysis pipeline. The three networks differ only in the raw wristband signals they read; they share the reference labels, architecture, training settings and family folds. Empatica’s sleep/wake detection is the manufacturer reference; LightGBM is reported in the Supplementary Material.

Empatica’s own sleep detection served as the manufacturer reference. A gradient-boosted tree model built on the wristband’s minute-level signals (LightGBM) is described in the Supplementary Methods. The code for every step is openly available (Code Availability).

### Participants

Participants were 185 children aged 10.0–17.8 years from 99 families in the Simons Sleep Project (SSP)^18^. SSP recruitment and procedures have been described previously^18^. Briefly, families with an autistic child and a non-autistic sibling, both 10–17 years old, were recruited from the Simons Powering Autism Research (SPARK) cohort, and all autistic children exceeded the autism cut-off of the Social Communication Questionnaire. Children recorded their sleep at home for approximately 2 weeks. ADHD diagnoses were reported by the parents. Children were grouped as typically developing (TD; no parent-reported diagnosis of autism or ADHD, n = 62) or as having a neurodevelopmental condition (NDD; autism and/or ADHD, n = 123: 42 autistic, 30 with ADHD and 51 with both; Table 4). All parents provided informed consent for the original SSP data collection, which was approved by the WCG IRB. The current secondary analysis of de-identified SSP data was approved by the Human Subjects Research Committee of Ben-Gurion University of the Negev (approval no. 1125-3).

### Devices

Sleep was recorded at home as part of the SSP^18^ with the Dreem3 headband (Beacon Biosignals), which records EEG from dry frontal and occipital electrodes at 250 Hz and accelerometry at 50 Hz. Families were instructed to start the recording when the child was ready to go to sleep. The Dreem automatic sleep-staging algorithm assigns each 30-s epoch to Wake, N1, N2, N3 or REM and leaves epochs it cannot score unscored. In adults, this algorithm agreed with consensus scoring of polysomnography on 83.5% of epochs^10^.

On the same nights, children wore an EmbracePlus wristband (Empatica Inc.), whose PPG sensor has been clinically validated for pulse oximetry^39^. The inputs of the networks were the raw PPG signal (blood volume pulse, BVP) and the raw 3-axis accelerometer signal, both sampled at 64 Hz. Empatica also provides minute-level measures, of which we used the percentage of the minute during which the device was worn (for wear detection) and Empatica’s sleep detection code (0, awake; 101, sleep; 102, short wake; 300, long wake), which served as the manufacturer’s sleep/wake classification and was not a model input. The other minute-level measures (activity and step counts, pulse rate, pulse-rate variability, skin temperature and respiratory rate) were used only by LightGBM (see supplementary Methods).

### Data selection and cleaning

We started from all 2,761 Dreem recordings of 194 children. A wristband minute was considered worn when Empatica reported ≥ 50% wear for that minute, and a recording was included when the wristband was worn for ≥ 80% of the Dreem recording. Wear was close to all-or-none within nights, typically reflecting removal of the band, for example for charging. Of the 2,761 recordings, 2,007 (185 children) met the wear criterion, and the 1,977 of these with a Dreem hypnogram formed the analysis set (Tables 4 and 5). Children contributed a median of 11 nights (range 1–25).

**Table 5.** Data selection: nights, children and 30-s epochs retained at each step.

| Step | Nights | Children | Epochs |
|---|---|---|---|
| Dreem recordings | 2,761 | 194 | – |
| Wristband worn ≥ 80% of the recording | 2,007 | 185 | – |
| With a Dreem hypnogram (analysis set) | 1,977 | 185 | 2,260,464 |
| Scored by Dreem | 1,974 | 185 | 1,710,815 |
| Dreem hypnogram matching the recording | 1,933 | 185 | 1,680,652 |
| In reliable stretches (epoch-level analyses) | 1,887 | 184 | 936,739 |
| ≥ 80% of epochs scored (night-level analyses) | 1,182 | 163 | – |
| Children with ≥ 200 reliable epochs (per-child analyses) | – | 176 | – |
| Children with ≥ 3 nights in the night-level set (child means) | – | 129 | – |

The 30-s Dreem epoch was the unit of analysis. Dreem and Empatica timestamps were converted to the recording’s local time zone through UTC. The raw signals were cut at the epoch boundaries of the Dreem hypnogram, and each epoch was assigned the Empatica minute-level values of the clock minute in which it began. Hypnogram epochs time-stamped more than 16 h after the start of the recording were discarded. The analysis set comprised 2,260,464 epochs, of which 1,710,815 (75.7%) were scored by Dreem.

Headband signal quality declined across the night: Dreem left 8.4% of epochs unscored in the first 3 h and 31.6% thereafter, and some scored epochs contained EEG artefact. Training on all scored epochs would expose the networks to these scoring errors, whereas restricting training to the first 3 h would under-represent late-night REM sleep. We therefore selected reliable stretches of the reference across the whole night.

Each recording was divided into consecutive, non-overlapping 10-min stretches (20 epochs). A stretch was considered reliable when at most 20% of its epochs were unscored, at most 30% of its sleep-scored epochs were noisy, and EEG quality markers were available for at least half of its epochs. Quality markers were computed for each 30-s EEG epoch by the SSP Dreem processing pipeline.

Noise was assessed for sleep-scored epochs on the F7–O1 and F8–O2 channels. An epoch was considered noisy when either channel was noisy or when its relative beta power was high. A channel was noisy when any of three criteria held. First, its kurtosis, maximum absolute amplitude, variance, root total power or log10 power at 20–40 Hz (an indicator of broadband contact noise) exceeded a per-child threshold of median + 3 × (75th percentile − median), computed over all of the child’s epochs from the lower of the two channels’ median and 75th percentile. Second, any of these five features exceeded its 95th percentile across all epochs of all children. Third, more than 0.5% of the epoch’s samples reached ±500 µV, an amplitude that indicates signal saturation. Relative beta power was considered high when the mean of the two channels was in the top 10% of all sleep epochs of the same Dreem stage, a marker of muscle or contact artefact. Wake epochs were not assessed for noise. Overall, 37.1% of sleep-scored epochs (545,938 of 1,470,944) were classified as noisy.

All scored epochs within reliable stretches, including wake epochs, served as reference labels, so that the rule did not remove awakenings. This retained 937,277 epochs (54.8% of scored epochs), 54% of which occurred after the first 3 h of the night. Reliable stretches covered 61% of the first 3 h and 33% of the remainder of the night. The retained labels comprised 17% Wake, 2% N1, 30% N2, 36% N3 and 14% REM. These reliable-stretch labels were used to train the networks and for all epoch-level evaluation.

Of the 113,919 10-min stretches, 47,347 (41.6%) were reliable; 30,506 (26.8%) were excluded because more than 20% of their epochs were unscored, 34,644 (30.4%) because more than 30% of their sleep-scored epochs were noisy, and 1,422 (1.2%) because EEG quality markers were missing for more than half of their epochs. The reliable stretches held 937,277 epochs from 1,888 nights. We excluded 41 nights whose Dreem hypnogram belonged to another recording (its timestamps did not overlap the EEG recording; mostly short second recordings filed under the same date), one of which held 538 reliable-stretch epochs. The remaining 936,739 reliable-stretch epochs from 1,887 nights of 184 children, all of which were scored by every model, were used for training and for all epoch-level analyses. Night-level measures were computed from whole nights, which also include epochs outside reliable stretches; to limit the effect of unscored epochs, they were analysed in the 1,182 nights (163 children) with ≥ 80% of epochs scored by Dreem (Methods, ‘Outcome measures and agreement statistics’). Table 5 summarizes these steps.

The thresholds of these rules were set in advance and were not tuned. To test whether the results depended on them, we varied each threshold in turn while keeping the others at the values above: stretches of 5 or 20 min; at most 10%, 30% or 40% unscored epochs; at most 20%, 40% or 50% noisy epochs; per-child multipliers of 2, 4 or 5 instead of 3; global 90th or 99th percentiles; and the top 5% or 20% of relative beta power. For each rule, the out-of-fold predictions of the networks, trained with the original rule, were scored on the epochs that the rule retained (746,687–1,186,367 epochs; Supplementary Table S1). Four-stage kappa ranged from 0.68 to 0.74 for the two pulse-based networks and from 0.58 to 0.66 for the motion-only network, being higher with stricter rules, and the pulse-based networks exceeded the motion-only network by 0.08–0.10 under every rule.

### Reference labels

The reference labels were the Dreem stages of the reliable-stretch epochs (Methods, ‘Data selection and cleaning’). Each network was trained on five classes: Wake, N1, N2, N3 and REM. The main analysis also used four classes, Wake, Light (N1 + N2), N3 and REM, obtained by merging N1 and N2 in each network’s five-class output, because N1 was rare (4.5% of scored epochs) and is the stage on which expert scorers agree least^34^. The four-class hypnogram is therefore identical to the five-class hypnogram with N1 and N2 merged.

Consensus reference. Because the Dreem algorithm is itself an automatic scorer, we also evaluated the networks against a stricter reference: the epochs on which Dreem and two independent open-source automatic scorers, YASA^40^ and the POPS stager of the Luna package (zzz.bwh.harvard.edu/luna), assigned the same stage. Both were applied, without retraining, to the same two frontal–occipital EEG channels used by Dreem (F7–O1 and F8–O2), and their epochs were aligned to the Dreem epochs by time and verified to be aligned across the whole night (Supplementary Methods S3). The networks were scored, with the same out-of-fold predictions, on the reliable-stretch epochs on which all three scorers agreed. Because the scorers rarely agreed on N1, this comparison used four-stage and wake/sleep measures.

### Network inputs

For each recording, the raw BVP and accelerometer signals were extracted from 1 h before the start of the recording to its end (at most 16 h after the start). Samples were linearly interpolated onto a uniform 64-Hz grid; grid points more than 1 s from a recorded sample were set to missing. Consecutive pairs of samples were then averaged, yielding 32 Hz. Per recording, BVP was robust-scaled (the median subtracted and divided by the interquartile range of the non-missing samples) and clipped to ±10; accelerometer axes were kept in g and clipped to ±4 g. Missing samples were set to 0. The median recording had no missing raw samples (mean 3.7%).

Each 30-s epoch thus comprised 960 samples per channel, and the three networks differed only in the channels they read. The pulse + motion network read five channels: BVP, accelerometer x, y and z, and a missing-data indicator marking samples in which either signal was missing. The pulse-only network read BVP and an indicator of missing BVP samples (2 channels), and the motion-only network read the three accelerometer axes and an indicator of missing accelerometer samples (4 channels). The only other input of every network was the time since the start of the recording in hours, robust-scaled with the median and interquartile range of the fit set (Methods, ‘Cross-validation by family’).

### Network architecture and training

The network combines three components that operate at increasing time scales, similar to how a human scorer considers the epoch itself, the surrounding minutes and its position in the night: a convolutional encoder that summarizes the raw signals within each 30-s epoch, a temporal convolutional network that adds information from the surrounding half hour, and a transformer that relates each epoch to the entire recording. A similar combination of a convolutional epoch encoder and a temporal convolutional network has been used to stage sleep from finger PPG^27^.

Each network assigns a stage to every 30-s epoch of a recording, using the whole recording as context. An epoch encoder, a one-dimensional convolutional network with five layers (32, 48, 64, 96 and 128 filters; kernel sizes 9, 9, 7, 7 and 5; stride 2; batch normalization and GELU activation), reads each epoch’s raw signals; the mean and SD of the last layer’s output over time (2 × 128 values) are projected to 64 features. The networks are not given heart rate or any other derived measure. These features are concatenated with the scaled time of night and projected to 128 features. A temporal convolutional network then combines information from neighboring epochs through five residual blocks, each comprising a convolution with kernel size 5 and dilation 1, 2, 4, 8 or 16 epochs, group normalization with a single group, GELU activation, a 1 × 1 convolution and dropout of 0.1, which gives a receptive field of ±62 epochs (±31 min). Finally, a two-layer transformer encoder (128 features, 4 attention heads, feed-forward size 256, dropout 0.1, pre-normalization) allows every epoch to draw on every other epoch of the recording, and a linear layer outputs five stage probabilities per epoch. The predicted stage was the most probable class. Apart from the number of input channels of the epoch encoder, the three networks were identical.

**Training.** The loss was cross-entropy computed on reliable-stretch epochs only, with class weights equal to the inverse class frequency in the fit set:

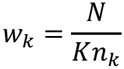

where *n_k_* is the number of fit-set epochs of class *k*, *N* the total and *K* the number of classes. Each training step used 8 nights. From each night we took a random 8-h window (960 epochs), so that the model saw every part of the night across steps; validation and test nights were always processed whole (up to 16 h). Optimiser: AdamW (learning rate 10⁻³, weight decay 10⁻²) with a cosine learning-rate schedule over at most 30 passes (learning epochs) through the fit set, gradient clipping at norm 1, and bfloat16 mixed precision. After each pass we computed the class-weighted loss on the validation families and kept the best model. Training stopped after 5 passes without improvement or at the 30-pass limit (best pass 11–28 across networks and folds). Each network was trained once, with a fixed random seed. The architecture and training settings were chosen in advance from common practice and were not tuned.

### Cross-validation by family

Because siblings share genes and home environment, all data splits were made by family. The 99 families were shuffled with a fixed seed and assigned in turn to five folds (19–20 families each). In each of five rounds, one fold served as the test set, a random 20% of the remaining families formed the validation set, used only for early stopping, and the rest formed the fit set, on which model parameters, input scaling and class weights were estimated. The three networks used identical fit, validation and test families in every round (Table 6). Each night was therefore scored exactly once by a network that had not seen the child or any sibling, and all reported results pool the five test folds. Test folds contained 346–432 nights because families contributed different numbers of nights. For release, each network was retrained on all families, with 20% of families held out for early stopping; these final networks were not used for any reported result. Because they were trained with the same procedure on more data, the cross-validated results estimate the accuracy expected of the released networks in new children.

**Table 6.** Family folds: mean number of families, children, nights and hours of reliable-stretch labels in the fit, validation and test sets per cross-validation round.

| Set (mean per round) | Families | Children | Nights | Reliable-label hours |
|---|---|---|---|---|
| Fit | 63 | 117 | 1,247 | 4,840 |
| Validation | 16 | 31 | 335 | 1,405 |
| Test | 20 | 37 | 395 | 1,561 |

### Outcome measures and agreement statistics

**Epoch level.** For each set of epochs we computed Cohen’s kappa, accuracy, and per-class precision, recall and F1:

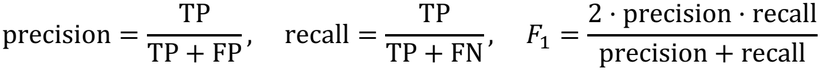

Macro F1 is the unweighted mean of the per-class F1 values, so that rare stages count as much as common ones. Wake/sleep kappa treats all sleep stages as one class. All epoch-level measures were computed on one common set of 936,739 reliable-stretch epochs (1,887 nights, 184 children) scored by every model; each measure was computed once on the pooled out-of-fold predictions of the five test folds, not averaged across folds. We also computed kappa within each night of the night-level set (see below), on all of its epochs scored by Dreem. Empatica’s sleep code (101 = sleep, all other codes = wake) was evaluated for wake versus sleep, on the 930,772 epochs of this set with a code and ≥ 50% wear, and for the night-level measures that do not require stages. Five-stage measures were computed in the same way on the five-class outputs, and for each night we also compared N1 and N2 minutes with Dreem.

**Night level.** From each hypnogram (Dreem or model), we derived total sleep time (TST; minutes of any sleep stage), sleep onset latency (SOL; minutes from the start of the recording to the first sleep epoch), wake after sleep onset (WASO; minutes of wake between the first and the last sleep epoch) and the percentage of sleep in Light, N3 and REM, computed on epochs scored by both Dreem and the model. Model measures used every epoch, whereas Dreem measures used only its scored epochs, so that unscored epochs counted as neither sleep nor wake. To limit the effect of unscored epochs, night-level agreement was computed on the 1,182 nights (163 children) with ≥ 80% of epochs scored by Dreem.

For each measure, we report the mean difference (model − Dreem; bias), the Bland–Altman 95% limits of agreement (bias ± 1.96 SD of the differences), the mean absolute error, Pearson’s r and the intraclass correlation for absolute agreement, ICC(A,1)^41^. Two further correlations address the two ways in which these measures are used. The within-child correlation was computed after subtracting each child’s mean from both the Dreem and the model values; it tests whether a model tracks night-to-night variation within a child, that is, whether it identifies the nights on which a child slept longer or shorter than that child’s usual. The child-mean correlation was computed between per-child means in the 129 children with ≥ 3 nights in the night-level set; it tests whether a model ranks children correctly, which matters for group comparisons.

### Comparison between networks

To test whether differences between the networks were consistent across children, we computed each measure separately for each child, from the out-of-fold predictions made when the child’s family was in the test fold. Four-stage kappa, five-stage kappa, macro F1 (four stages), wake F1 and REM F1 were computed on the reliable-stretch epochs of each child with ≥ 200 such epochs (n = 176 children; REM F1 in the 174 children with Dreem REM epochs), and the F1 of each stage was computed for the children with ≥ 10 Dreem epochs of that stage (168–176 children). Networks were compared pairwise with two-sided Wilcoxon signed-rank tests on the per-child differences, and we report the share of children in whom one network exceeded the other. For the F1 of each stage, a Friedman test across the three networks was followed by pairwise Wilcoxon tests with Holm correction within the stage.

Comparison with a published approach. To compare the networks with a previously published wrist algorithm, we reimplemented a publicly available approach that combines PPG heart rate and accelerometry^21^ and retrained it in the same family folds. This approach classifies each epoch from three features, a smoothed activity count, the variability of heart rate around the epoch and a cosine proxy of the time of night, with four classifiers (logistic regression, k-nearest neighbours, random forest and a neural network), for wake versus sleep and for wake, NREM and REM sleep. Heart rate was derived from the beats detected in the raw BVP, and Empatica’s minute-level activity counts replaced the counts computed from raw acceleration in the original study (Supplementary Methods S2). For this comparison, the stages of the networks were merged into the same classes, and each epoch was assigned the most probable class, as for the networks, rather than the decision thresholds tuned in the original study.

### Neurodevelopmental conditions and age

To test whether accuracy depended on neurodevelopmental condition or age, each per-child measure (176 children from 97 families) and the per-child mean absolute errors of TST and WASO (163 children from 94 families) were modelled with linear mixed-effects models that included group (NDD vs TD), age and sex as fixed effects and a random intercept for family, to account for siblings. Models were fitted by maximum likelihood. Tests were two-sided with α = 0.05 and were not corrected for multiple comparisons.

### Software and computing

Analyses were performed in Python 3.11 with pandas, NumPy, SciPy, scikit-learn and statsmodels; the consensus reference used YASA 0.6.4 and Luna (lunapi 0.0.6). The networks were implemented in PyTorch 2.6 and trained on single NVIDIA A100 or H100 graphics processing units of the Flatiron Institute computing cluster (CUDA 12.5, cuDNN 8.9). Cross-validation of the three networks required about 1 GPU-hour.

## Data Availability

The SSP data analysed here are available to qualified researchers through SFARI Base^18^.

## Code Availability

Code and trained network weights are openly available as PPGStage at https://github.com/Micha098/PPGStage: the pulse + motion network on the main branch, and the pulse-only and motion-only networks on the ppg-only and motion-only branches. Supplementary Table S7 lists the script for each step of the analysis.

## Data Availability

The Simons Sleep Project data analysed in this study (wristband, EEG headband and questionnaire data) are available to approved researchers through SFARI Base (https://base.sfari.org) after an application. The trained PPGStage models and the code used for training, evaluation and the analyses are openly available at https://github.com/Micha098/PPGStage.

https://github.com/Micha098/PPGStage

## Acknowledgements

This work was supported by the Simons Foundation Autism Research Initiative (SFARI; Award No. 00010173). We thank the SSP families for their participation.

## Author Contributions

M.H. conceived and designed the study, performed the analyses and wrote the manuscript.

