## supplementary information for "Sleep staging from raw wrist photoplethysmography and accelerometry in children with and without neurodevelopmental conditions"

Micha Hacohen¹˒²

¹Psychology Department, Ben-Gurion University of the Negev, Beer-Sheva, Israel

²Azrieli National Centre for Autism and Neurodevelopment Research, Ben-Gurion University of the Negev, Beer-Sheva, Israel

**Corresponding author:** Micha Hacohen, michaha@post.bgu.ac.il

### Supplementary Methods

#### S1. LightGBM baseline

To compare the networks with a strong model built on the wristband’s processed signals, we trained a gradient-boosted decision-tree classifier (LightGBM) on Empatica’s minute-level measures, with the same reliable-stretch labels (five classes), the same test folds and the same evaluation as the networks (main text, Methods).

**Inputs.** Minute-level measures were set to missing in minutes with < 50% wear. Because LightGBM classifies each epoch independently, the night’s context was provided through 39 hand-crafted features per epoch: the six minute-level signals (activity counts, step counts, pulse rate, pulse-rate variability, skin temperature and respiratory rate); pulse rate and skin temperature relative to the night’s median; the position in the night, as hours since the start of the recording and as the fraction of the recording elapsed; for activity, pulse rate, pulse-rate variability and skin temperature, the centred rolling mean and SD over 5, 15 and 31 min and the centred rolling maximum over 15 min; and the number of consecutive preceding epochs without movement.

**Model.** We used a multiclass objective with a learning rate of 0.05, up to 2,000 trees with 63 leaves, a minimum of 200 epochs per leaf, row subsampling of 0.5 at every iteration, feature subsampling of 0.7, and class weights inversely proportional to class frequency in the fit set. Training stopped when the multiclass log-loss on the validation families had not improved for 50 trees, and the predicted stage was the class with the highest probability. LightGBM used the same test folds as the networks but drew its validation families separately with the same procedure, so that in four of the five folds its validation families differed from those of the networks. LightGBM (version 4.7) was trained on a laptop processor.

#### S2. Published-approach benchmark

**Features.** We reimplemented the approach of Walch et al.^1^ from its public code (github.com/ojwalch/sleep_classifiers) and retrained it on SSP data in the same five family folds as the networks. Three features were computed for each 30-s epoch, as in the original code. Activity: activity counts were interpolated to 1-s resolution and averaged over the epoch ± 285 s with Gaussian weights (σ = 50 s); the original study computed counts from raw acceleration, whereas we used Empatica’s minute-level activity counts. Heart rate: heart rate from the valid beats detected in the raw BVP (40–180 bpm, inter-beat intervals within 20% of the local median) was interpolated to 1-s resolution, filtered with a difference-of-Gaussians kernel (σ = 120 and 600 s), divided by the night’s 90th percentile of its absolute value and summarized by its SD over the epoch ± 285 s; epochs more than 5 min from a valid beat (8.4% of epochs) were given the training-set median. Time: a cosine of the time since the start of the recording with a 24-h period and a 5-h phase shift.

**Classifiers.** Four classifiers were trained with the original settings and parameter grids: logistic regression, k-nearest neighbours, a random forest and a neural network with three hidden layers of 15 units, with balanced class weights for logistic regression and the random forest. Parameters were selected by 3-fold cross-validation on 100,000 randomly sampled training epochs, and each classifier was then fitted on all training epochs (the reliable-stretch epochs of the fit and validation families of each fold). As in the original study, separate classifiers were trained for wake versus sleep and for wake, NREM and REM sleep; each epoch was assigned its most probable class (the original study also reported performance at decision thresholds tuned to balance the classes, which we did not apply; with the most probable class, three of the four classifiers rarely predicted REM sleep). The networks’ five-stage outputs were merged into the same classes for the comparison.

#### S3. Consensus reference

**Scorers. Each Dreem recording was rescored with YASA (version 0.6.4)^2^ and with the POPS stager of Luna (lunapi 0.0.6; s2 model library, two-channel mode). Both read the F7–O1 and F8–O2 channels of the unclipped EEG derived from the headband’s raw data, across the whole recording and without additional filtering. YASA, given each child’s age and sex, staged each channel separately, and its stage was the class with the highest mean probability across the two channels. POPS read both channels together, with its default filtering and edge detection.**

**Alignment. Neither scorer was retrained, and their epochs were aligned to the Dreem epochs as follows. In 103 recordings, the sampling rate stored in the EDF file converted from the headband’s raw data (249 or 251 Hz) differed from the true rate of about 250 Hz, which made the scorers’ epochs drift progressively, by about five epochs at the end of the night; these signals were resampled from their true rate to 250 Hz. Each recording was then cropped to begin on a Dreem epoch boundary, every epoch was time-stamped, and the Dreem stage was joined to it by time (± 15 s); in every night, the joined Dreem stages were identical to the reference labels of the main analysis. Alignment was verified by the agreement between Dreem and each scorer at lags of −10 to +10 epochs in each quarter of the night, pooled across nights: agreement peaked at lag 0 in every quarter (for POPS in the second quarter, within 0.1 percentage points of the peak) except the first quarter for POPS, in which the scorers differed in where sleep began. The consensus was defined on the reliable-stretch epochs of the main analysis (main text, Methods) that were scored by all three scorers.**

### Supplementary Results

Supplementary Table S1 shows the agreement of the networks when reliable stretches were selected with each alternative threshold (main text, Methods). The published approach of Walch et al.^1^ (Supplementary Methods S2) reached a wake/sleep kappa of 0.72–0.78 and a wake/NREM/REM kappa of 0.43–0.50 across its four classifiers, against 0.85 and 0.65–0.77 for the three networks; its REM F1 was 0.00–0.40, against 0.56–0.75 (Supplementary Table S2).

Supplementary Table S6 shows the agreement of the networks and LightGBM with the consensus of Dreem, YASA and POPS (main text, Results) and with Dreem on the same epochs. Pairwise five-stage kappa was 0.60 between Dreem and YASA, 0.50 between Dreem and POPS and 0.50 between POPS and YASA (wake/sleep kappa 0.70, 0.42 and 0.41).

**Supplementary Table S1. Agreement with Dreem when reliable stretches were selected with alternative thresholds, each varied in turn with the others at their main-analysis values. The same out-of-fold predictions (networks trained with the main-analysis rule) were scored on the epochs retained by each rule. IQR, 75th percentile − median (per child).**

| Rule for reliable stretches | Epochs | Four-stage kappa (pulse + motion / pulse / motion) | Wake/sleep kappa (pulse + motion / pulse / motion) |
| --- | --- | --- | --- |
| Main analysis (10 min; ≤ 20% unscored; ≤ 30% noisy; median + 3 × IQR; 95th percentile; beta top 10%) | 936,739 | 0.71 / 0.71 / 0.62 | 0.85 / 0.85 / 0.85 |
| Stretches of 5 min | 984,584 | 0.71 / 0.71 / 0.61 | 0.85 / 0.85 / 0.85 |
| Stretches of 20 min | 886,696 | 0.70 / 0.70 / 0.61 | 0.84 / 0.85 / 0.85 |
| ≤ 10% unscored | 927,677 | 0.71 / 0.71 / 0.62 | 0.85 / 0.85 / 0.85 |
| ≤ 30% unscored | 942,266 | 0.71 / 0.71 / 0.62 | 0.85 / 0.85 / 0.85 |
| ≤ 40% unscored | 945,681 | 0.71 / 0.71 / 0.62 | 0.85 / 0.85 / 0.85 |
| ≤ 20% noisy | 746,687 | 0.74 / 0.74 / 0.65 | 0.88 / 0.88 / 0.88 |
| ≤ 40% noisy | 1,077,371 | 0.69 / 0.69 / 0.60 | 0.83 / 0.83 / 0.83 |
| ≤ 50% noisy | 1,186,367 | 0.68 / 0.68 / 0.58 | 0.81 / 0.81 / 0.81 |
| Per-child median + 2 × IQR | 852,357 | 0.72 / 0.72 / 0.63 | 0.86 / 0.86 / 0.86 |
| Per-child median + 4 × IQR | 973,603 | 0.71 / 0.70 / 0.61 | 0.85 / 0.85 / 0.85 |
| Per-child median + 5 × IQR | 993,165 | 0.70 / 0.70 / 0.61 | 0.84 / 0.84 / 0.85 |
| Global 90th percentile | 935,144 | 0.71 / 0.71 / 0.62 | 0.85 / 0.85 / 0.85 |
| Global 99th percentile | 936,759 | 0.71 / 0.71 / 0.62 | 0.85 / 0.85 / 0.85 |
| Beta top 5% | 1,034,776 | 0.69 / 0.69 / 0.60 | 0.84 / 0.84 / 0.84 |
| Beta top 20% | 749,097 | 0.74 / 0.74 / 0.66 | 0.87 / 0.87 / 0.87 |

**Supplementary Table S2. The published approach of Walch et al.^1^, retrained on SSP data in the same family folds, against the networks and LightGBM on the same 936,739 reliable-stretch epochs. The networks’ stages were merged into wake, NREM and REM sleep.**

| Model | Wake/sleep kappa | Wake/NREM/REM kappa | Macro F1 (3 classes) | REM F1 |
| --- | --- | --- | --- | --- |
| Walch et al.: logistic regression | 0.74 | 0.46 | 0.56 | 0.03 |
| Walch et al.: k-nearest neighbours | 0.77 | 0.50 | 0.56 | 0.00 |
| Walch et al.: random forest | 0.72 | 0.43 | 0.63 | 0.40 |
| Walch et al.: neural network | 0.78 | 0.50 | 0.57 | 0.00 |
| Pulse + motion | 0.85 | 0.77 | 0.85 | 0.75 |
| Pulse only | 0.85 | 0.77 | 0.85 | 0.75 |
| Motion only | 0.85 | 0.65 | 0.77 | 0.56 |
| LightGBM | 0.85 | 0.68 | 0.79 | 0.60 |

LightGBM separated sleep from wake as well as the networks (wake/sleep kappa 0.85) but staged sleep less accurately than the pulse + motion network (four-stage kappa 0.62 vs 0.71; macro F1 0.73 vs 0.80; Supplementary Table S3, Supplementary Figure S5). The largest differences were in REM (F1 0.60 vs 0.75) and Light sleep (0.64 vs 0.72). Per child, the pulse + motion network had a higher five-stage kappa than LightGBM in 91% of children (mean 0.66 vs 0.57, Wilcoxon p < 10⁻²⁴) and a higher REM F1 in 93%. Per night, LightGBM measured total sleep time and sleep onset latency similarly to the networks, and tracked WASO slightly better within children (within-child r 0.59 vs 0.47–0.54; Supplementary Table S4). As for the networks, its staging accuracy did not differ between children with and without autism and/or ADHD, or with age (Supplementary Table S5).

**Supplementary Table S3.** Epoch-level agreement with Dreem on the same 936,739 reliable-stretch epochs: LightGBM and the pulse + motion network. Per-night kappa: all epochs scored by Dreem in each night of the night-level set, as in Table 1.

| Measure | Pulse + motion | LightGBM |
| --- | --- | --- |
| Wake/sleep kappa | 0.85 | 0.85 |
| F1 sleep / wake | 0.98 / 0.87 | 0.97 / 0.87 |
| Four-stage kappa (macro F1) | 0.71 (0.80) | 0.62 (0.73) |
| F1 Wake / Light / N3 / REM | 0.87 / 0.72 / 0.84 / 0.75 | 0.87 / 0.64 / 0.79 / 0.60 |
| Five-stage kappa (macro F1) | 0.68 (0.70) | 0.59 (0.63) |
| F1 N1 / N2 | 0.35 / 0.70 | 0.28 / 0.60 |
| Per-child five-stage kappa, mean | 0.66 | 0.57 |
| Per-night four-stage kappa, median (IQR) | 0.65 (0.57–0.72) | 0.54 (0.46–0.60) |

**Supplementary Table S4.** Night-level agreement with Dreem (1,182 nights, 163 children): LightGBM and the pulse + motion network. Columns as in Table 2.

| Measure | Dreem mean (SD) | Model | Bias (95% LoA) | MAE | r | ICC | Within-child r | Child-mean r |
| --- | --- | --- | --- | --- | --- | --- | --- | --- |
| Total sleep time (min) | 451.7 (107.0) | Pulse + motion | +28.1 (-63.0 to 119.2) | 36.0 | 0.91 | 0.88 | 0.89 | 0.91 |
|  |  | LightGBM | +21.2 (-63.7 to 106.2) | 30.5 | 0.92 | 0.90 | 0.90 | 0.90 |
| Sleep onset latency (min) | 35.6 (41.3) | Pulse + motion | -1.4 (-41.9 to 39.1) | 7.4 | 0.89 | 0.89 | 0.87 | 0.96 |
|  |  | LightGBM | +0.6 (-43.7 to 44.8) | 8.6 | 0.85 | 0.85 | 0.83 | 0.96 |
| WASO (min) | 26.1 (33.6) | Pulse + motion | -9.5 (-69.7 to 50.6) | 16.6 | 0.57 | 0.55 | 0.49 | 0.83 |
|  |  | LightGBM | -4.6 (-67.3 to 58.1) | 16.2 | 0.64 | 0.63 | 0.59 | 0.89 |
| Light sleep (% of sleep) | 47.4 (10.5) | Pulse + motion | +0.7 (-20.7 to 22.0) | 8.3 | 0.32 | 0.30 | 0.41 | 0.18 |
|  |  | LightGBM | +0.3 (-25.7 to 26.3) | 10.6 | 0.16 | 0.16 | 0.29 | 0.09 |
| N3 (% of sleep) | 32.0 (10.9) | Pulse + motion | -2.0 (-22.7 to 18.7) | 8.2 | 0.43 | 0.41 | 0.53 | 0.35 |
|  |  | LightGBM | -1.6 (-25.9 to 22.6) | 9.7 | 0.33 | 0.33 | 0.53 | 0.25 |
| REM (% of sleep) | 20.6 (8.2) | Pulse + motion | +1.3 (-13.7 to 16.3) | 5.7 | 0.45 | 0.42 | 0.49 | 0.36 |
|  |  | LightGBM | +1.3 (-18.9 to 21.5) | 8.1 | 0.28 | 0.27 | 0.36 | 0.19 |

**Supplementary Table S5.** LightGBM: per-child accuracy by group (TD, typically developing; NDD, autism and/or ADHD) and mixed-model effects of NDD and age (random intercept for family; adjusted for sex).

| Network | Measure | TD | NDD | NDD effect b (p) | Age effect b/year (p) |
| --- | --- | --- | --- | --- | --- |
| LightGBM | Five-stage kappa | 0.57 | 0.58 | +0.017 (0.33) | -0.003 (0.43) |
|  | Wake F1 | 0.78 | 0.83 | +0.039 (0.14) | +0.007 (0.21) |
|  | REM F1 | 0.55 | 0.52 | -0.032 (0.27) | +0.009 (0.16) |
|  | \|WASO error\| (min) | 16.3 | 22.9 | +3.9 (0.51) | -0.3 (0.84) |

**Supplementary Table S6. Agreement with the consensus of three automatic EEG scorers (491,837 epochs on which Dreem, YASA and POPS assigned the same stage) and with Dreem on the same 935,069 reliable-stretch epochs scored by all three. N1, which was nearly absent from the consensus, is merged with N2 into Light sleep. Empatica: wake/sleep only, on the consensus epochs with an Empatica code and ≥ 50% wear.**

| Model | Reference | Four-stage kappa (macro F1) | Wake/sleep kappa | F1 Wake / Light / N3 / REM |
| --- | --- | --- | --- | --- |
| Pulse + motion | Consensus | 0.78 (0.84) | 0.88 | 0.90 / 0.79 / 0.90 / 0.78 |
|  | Dreem | 0.71 (0.80) | 0.85 | 0.87 / 0.72 / 0.84 / 0.75 |
| Pulse only | Consensus | 0.78 (0.84) | 0.88 | 0.89 / 0.79 / 0.91 / 0.78 |
|  | Dreem | 0.71 (0.79) | 0.85 | 0.87 / 0.72 / 0.84 / 0.75 |
| Motion only | Consensus | 0.67 (0.74) | 0.88 | 0.90 / 0.67 / 0.88 / 0.52 |
|  | Dreem | 0.62 (0.72) | 0.85 | 0.88 / 0.63 / 0.81 / 0.56 |
| LightGBM | Consensus | 0.68 (0.77) | 0.90 | 0.91 / 0.69 / 0.86 / 0.60 |
|  | Dreem | 0.62 (0.73) | 0.85 | 0.87 / 0.64 / 0.79 / 0.60 |
| Empatica | Consensus | – | 0.71 | – |

Supplementary Table S7. Analysis scripts in the code repository.

| Step | Script | What it does |
| --- | --- | --- |
| Epoch table | training/build_epochs.py | Selects worn nights, aligns Dreem epochs with wristband minutes |
| Reference labels | training/build_label_masks.py | Builds the reliable-stretch mask from Dreem scoring and EEG quality |
| Raw signals | training/prep/cut_bvp_nights.py, training/prep/cut_acc_nights.py, training/prep/pack_raw.py | Cuts raw BVP and accelerometer per night, resamples to 32 Hz, packs 30-s epochs |
| LightGBM | training/baseline_lgbm.py | Features, training and prediction |
| Deep network | training/rawnet.py, training/rawnet.sbatch | Network, training and prediction, one family fold per GPU job; time-of-night scaling from training/minute_inputs.py; training/merge_5stage.py merges N1 and N2 for four-stage results |
| Epoch metrics, groups | training/evaluation/paper_metrics.py | Kappa, F1, confusion matrices, per-child metrics, group and age regressions |
| Night measures | training/evaluation/paper_tables.py | Night-level agreement for both models |
| Five stages | training/evaluation/score_5stage.py | Five-stage metrics and N1/N2 minutes |
| Scored nights | training/evaluation/export_scored_nights.py | Exports every night's network hypnogram and the agreement figures |
| Consensus reference | training/reference/auto_staging.py, training/evaluation/consensus_validation.py | Rescores the Dreem EEG with YASA and POPS on the Dreem epoch grid; scores the networks against the epochs on which Dreem, YASA and POPS agree |

### Supplementary Figures

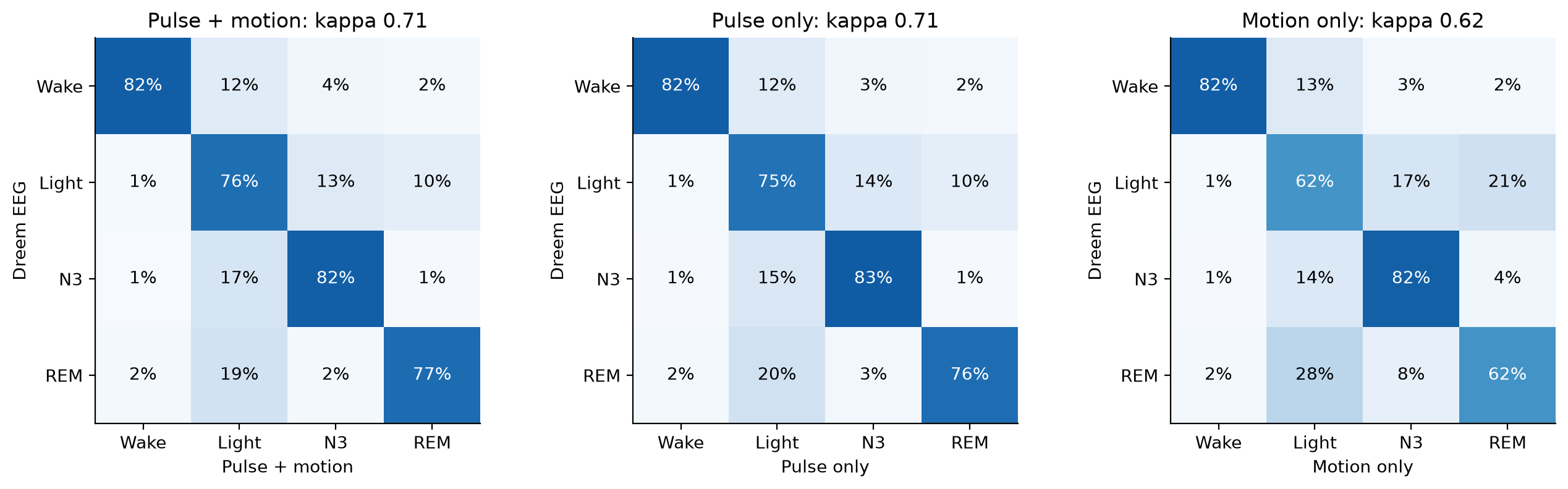

**Supplementary Figure S1. Four-stage confusion matrices of the three networks against Dreem on reliable-stretch epochs (moved from the main text). Each row is a Dreem stage and sums to 100%.**

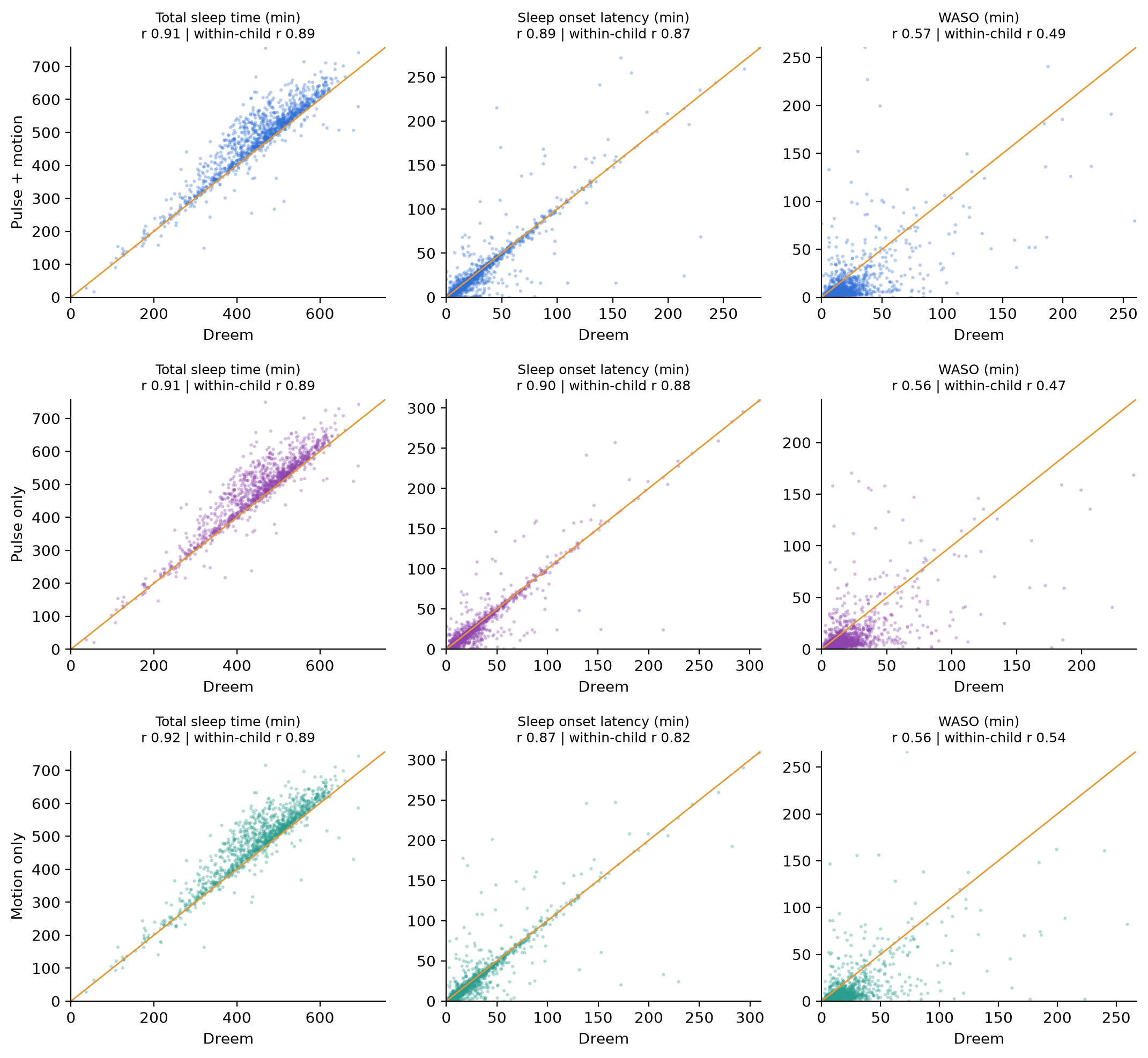

**Supplementary Figure S2. Night-level measures from the three networks against Dreem, per night (1,182 nights). The line is identity; panel titles give Pearson’s r and within-child r.**

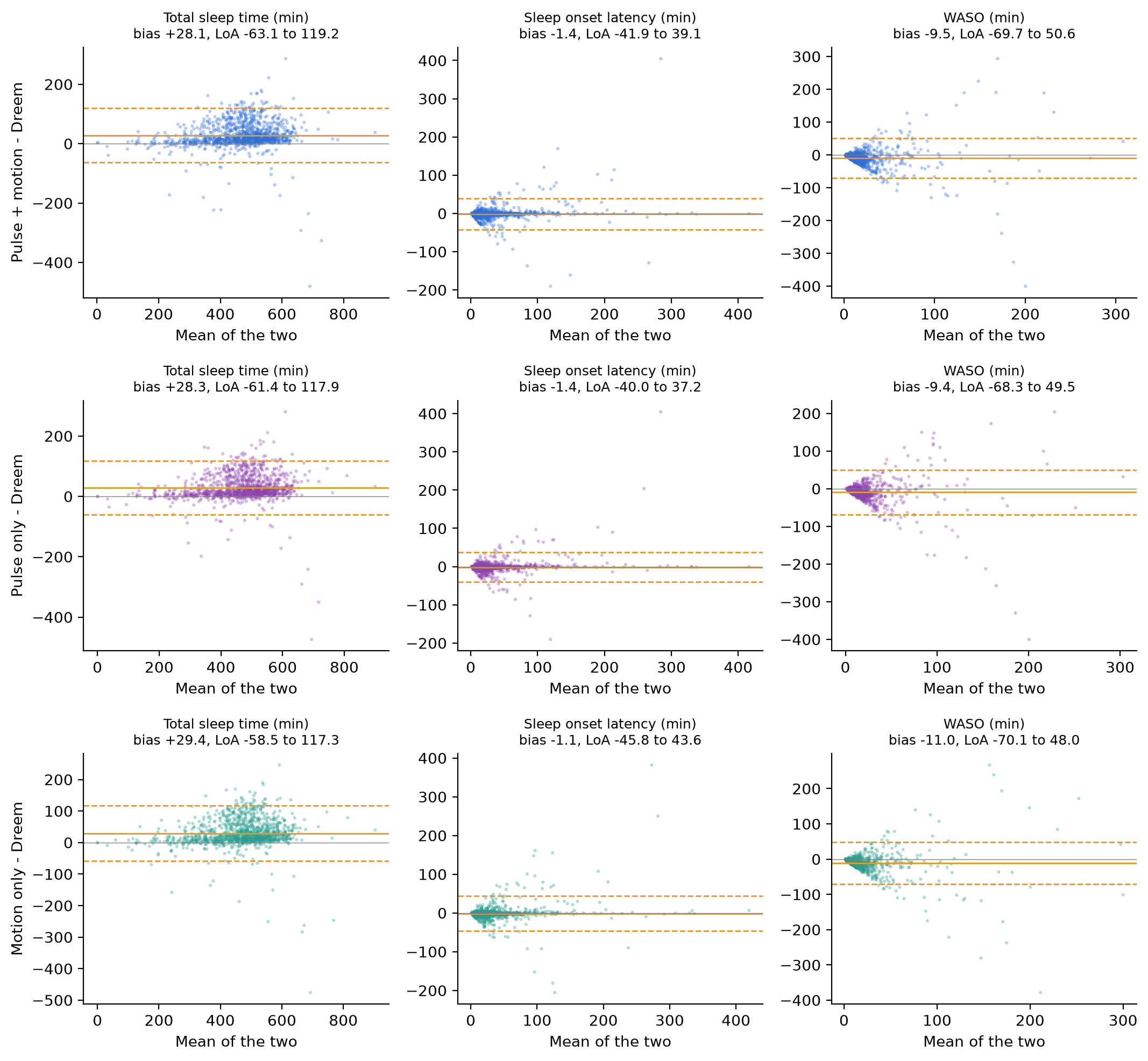

**Supplementary Figure S3.** Bland–Altman plots of the night-level measures for the three networks: the difference (network − Dreem) against the mean of the two, per night (1,182 nights). Solid line: bias; dashed lines: 95% limits of agreement.

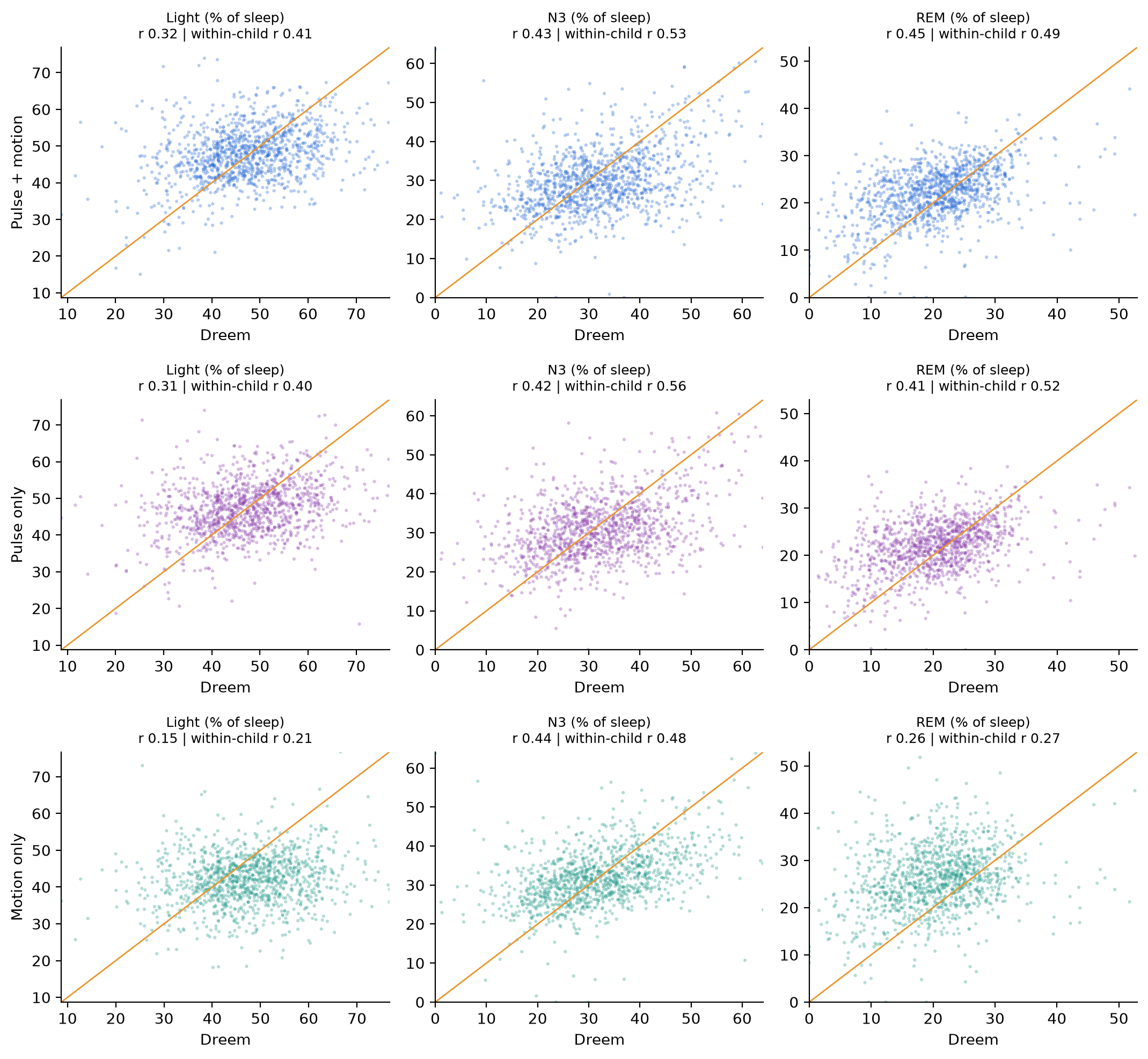

**Supplementary Figure S4.** Percentage of sleep in Light, N3 and REM per night from the three networks against Dreem (1,181 nights). The line is identity; panel titles give Pearson’s r and within-child r.

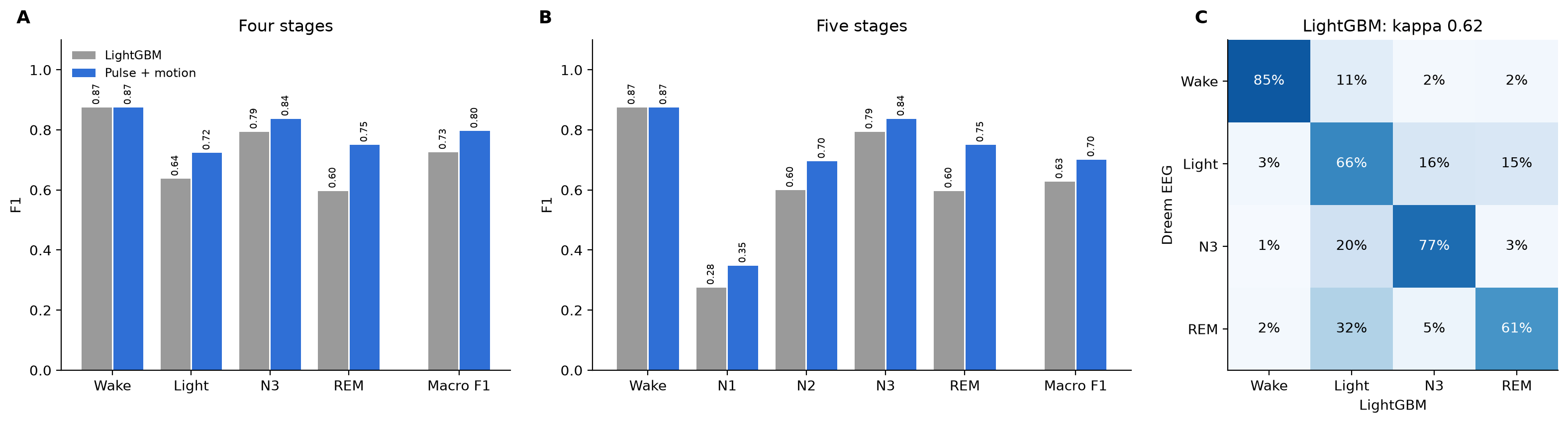

**Supplementary Figure S5.** LightGBM compared with the pulse + motion network on reliable-stretch epochs: F1 per stage for (A) four and (B) five stages, and (C) LightGBM’s four-stage confusion matrix (each row is a Dreem stage and sums to 100%).
